# Partial bisulfite conversion enables detection of microsatellite instability in cancers at single-repeat resolution

**DOI:** 10.64898/2026.12.22.26371252

**Authors:** Matthew A. Moss, Joan Alexander, Michael Krasnitz, Jude Kendall, Zhezhen Yu, Siran Li, Asya Stepansky, Inessa Hakker, Antoine Gruet, Julie Rosenbaum, Arisa Kapedani, Arvind Rishi, Marina Frimer, Gary L. Goldberg, Michael Wigler, Zihua Wang, Dan Levy

## Abstract

Microsatellite instability is an important biomarker for DNA mismatch-repair deficiency that can be used to classify cancer and guide treatment. We previously described how partial bisulfite mutagenesis suppresses PCR slippage. Here we used this approach, which we call STORM, to compare molecular repeat lengths at 1,260 microsatellite loci (630 C and 630 AC repeats) in endometrial and ovarian biopsies from 97 patients with those in matched blood. The proportion of C loci with excess length changes separated the biopsies into two distinct nonoverlapping groups: 19 microsatellite instability-high (MSI-H) and 78 microsatellite stable (MSS) biopsies. At C repeats, MSS changes were mostly single-unit shifts at one allele, whereas MSI-H changes were larger and often involved both alleles. In simulated dilutions of biopsy DNA with matched blood DNA, median detection limits at the scale of the current assay were 0.50% tumor fraction for MSI-H and 8.3% for MSS. The share of the signal from multi-unit changes also supported classification as MSI-H or MSS. The MSI assignments agreed with mismatch-repair protein staining in 65 of 68 biopsies. On re-review, two of the three discordant staining calls were revised. In the remaining biopsy, whole-genome sequencing supported the STORM classification. Resolving changes as small as a single repeat unit reveals a measurable tumor signal even in cancers classified as microsatellite stable.

## 1 Introduction

Microsatellites are stretches of DNA composed of tandem repeats of one to six base pairs. During DNA replication, polymerase slippage can add or remove repeat units. Mismatch repair corrects most of these errors; those that escape become length changes inherited by descendant cells (Strand et al., 1993). Such changes accumulate slowly in cells with functioning repair and much faster when repair fails (Strand et al., 1993; Parsons et al., 1993). Tumors are described as mismatch-repair proficient (pMMR) or deficient (dMMR) according to the state of their repair machinery, commonly assessed by staining for mismatch-repair enzymes (Hampel et al., 2006; Ferguson et al., 2014; Concin et al., 2021). Microsatellite instability-high (MSI-H) and microsatellite stable (MSS) describe the resulting pattern of repeat-length changes across the genome. MSI-H tumors show widespread changes, whereas MSS tumors have changes at fewer repeats (Halford et al., 2002; Graham et al., 2008; Salipante et al., 2014; Bonneville et al., 2017). Most dMMR tumors are MSI-H, and most pMMR tumors are MSS, but these classifications do not always agree (Ferguson et al., 2014; Dedeurwaerdere et al., 2021; Nádorvári et al., 2024).

Microsatellite instability (MSI) status guides treatment (Loukovaara et al., 2021), including the use of immune checkpoint inhibitors (Le et al., 2015; Lin et al., 2024). In endometrial cancer, however, conventional molecular MSI assays can miss a substantial fraction of tumors that staining classifies as dMMR (Dedeurwaerdere et al., 2021; Nero et al., 2026), and when assessing eligibility for immunotherapy, the College of American Pathologists (CAP) recommends staining over molecular MSI testing (Bartley et al., 2022). Determining MSI status by molecular testing can also be difficult when tumor DNA makes up only a small fraction of the sample, as in stroma-rich biopsies or plasma (Diehl et al., 2008; Lin et al., 2024). A more precise measurement of repeat-length changes could help with both of these issues.

The repetitive structure that makes microsatellites prone to change in cells also complicates their measurement. Polymerase slippage during amplification and errors during sequencing often bury biological signal in measurement noise (PCR: Clarke et al., 2001; Illumina, PacBio and Oxford Nanopore sequencing: Jeanjean et al., 2025). We previously described a method to reduce slippage during amplification (Wang et al., 2022). Partial bisulfite treatment changes cytosines at random positions, interrupting the repetitive sequence without changing its length. We call this approach STORM (Stabilization of Repeats by Mutation). We can copy the interrupted templates with much less slippage and distinguish molecules that differ in length by a single repeat unit. From the sequence reads, we then count how many molecules of each repeat length are present at each locus. In this study, we apply STORM to endometrial and ovarian biopsies and matched blood from 97 patients. Each patient’s blood provides the baseline for identifying repeat-length changes in the biopsy. The proportion of C loci with excess length changes separates MSI-H from MSS biopsies by a wide margin. We use an allele-resolved model to infer how many repeat units each allele gained or lost in the tumor. MSS biopsies show mostly single-unit shifts at one allele, whereas MSI-H biopsies show larger, multi-unit contractions, often at both alleles. We then simulate dilution of biopsies with their matched blood to estimate the lowest tumor fractions needed for detection and classification. Finally, we compare our MSI-H and MSS assignments with mismatch-repair status assessed by routine immunohistochemistry.

## 2 Results

### 2.1 Matched blood determines the baseline for shift detection

We analyzed biopsies and matched blood from 97 patients with suspected gynecological cancer (Methods, Section 4.1 and Supplementary Tables S1 and S2). Clinical mismatch-repair immunohistochemistry (IHC) results were available for 68 patients. We targeted 1,260 loci with the oligonucleotide capture panel described previously (Wang et al., 2022): 630 C mononucleotide repeats and 630 AC dinucleotide repeats.

We used STORM to measure repeat lengths in individual DNA molecules from each biopsy and its matched blood. When a polymerase copies a repeat, slippage can change the number of repeat units in the copy. To reduce slippage during amplification, we first treated the DNA with bisulfite to interrupt the repeats while preserving their length (Methods, Section 4.2). We retained molecules whose longest uninterrupted run after treatment was five repeat units or fewer. For molecules with a run of exactly five units, the estimated length-calling error per read was 0.17% for C repeats and 0.37% for AC repeats (Methods, Section 4.5 and Supplementary Figure S1). We grouped reads by template tag, so each original molecule contributed one length call, then corrected the counts to offset the lower recovery of longer repeats (Methods, Section 4.6).

Figure 1a shows the repeat lengths we measured at one C locus in a patient’s blood and biopsy. In blood, most molecules carried a 13- or 14-base repeat, the two germline lengths at this locus. We grouped molecules of either length in the **G** channel and all remaining molecules in the **R** channel, using the same two germline lengths for blood and biopsy (Methods, Section 4.8). Only 2% of molecules in blood fell in R, compared with 39% in the biopsy. Most of this excess came from molecules with a 12-base repeat.

**Figure 1:**
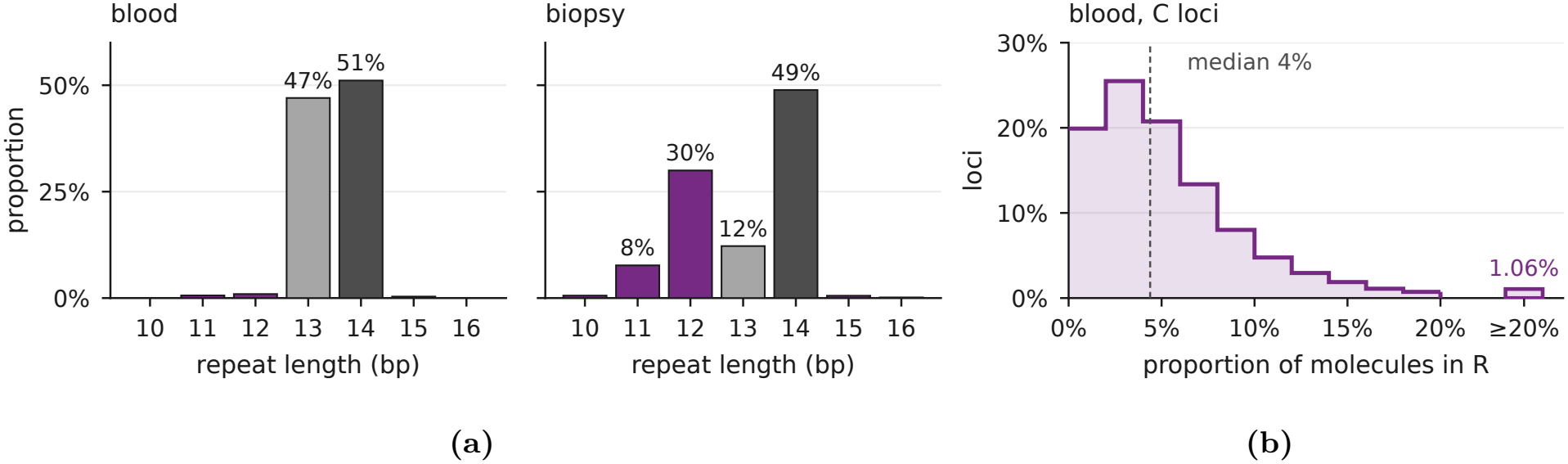
Matched blood defines the G and R channels at C repeats. **(a)** Repeat-length proportions at one C locus in blood and its matched biopsy. Germline alleles defined by blood: A at 14 bp and B at 13 bp, which together form G; every other length is grouped into R. **(b)** Each observation is the fraction of molecules in R at one C locus in the blood of one patient. The distribution includes loci with a confident genotype and sufficient coverage across all 97 patients. The dashed line marks the median, 4%. The separate bin at the right contains all observations with *R ≥* 20%. In blood, the non-germline fraction was generally higher at longer germline C alleles (Supplementary Figure S3a). AC versions of both panels are in Supplementary Figure S2.

At many C loci, we measured molecules in blood whose repeat lengths differed from the germline lengths. Across patients and C loci, the median fraction of blood molecules in R was 4% (Figure 1b, with a corresponding median of 1% at AC loci in Supplementary Figure S2b). The median at C loci far exceeds the estimated per-read length-calling error of 0.17% at C repeats and is consistent with somatic repeat-length changes in blood (Coolbaugh-Murphy et al., 2005).

### 2.2 C-shift proportions separate MSI-H from MSS biopsies

For each biopsy, we measured the proportion of loci that shifted relative to the matched blood sample, separately for C and AC repeats. In Figure 1a, we compared the fraction of molecules with non-germline repeat lengths (the R fraction) in a biopsy and its matched blood at one C locus. To make the same comparison across the panel, we first determined which loci were **eligible** for testing in each biopsy–blood pair. Eligibility required a confident blood genotype, an R fraction below 20% in blood and sufficient molecule coverage in both samples (Methods, Section 4.8). Among eligible C loci, median coverage was 290 molecules per locus in biopsies and 284 in blood, compared with 186 and 195, respectively, at AC loci.

At each eligible locus, we tested whether the non-germline fraction was higher in the biopsy than in matched blood, using a one-sided Fisher’s exact test on the G and R channels (the **paired test**). We called a locus shifted when its *p*-value was at or below a cutoff chosen to yield, on average, no more than 0.1 false shift calls per biopsy and repeat class (Methods, Section 4.8). Before turning to the full cohort, we use two biopsies to illustrate how the fraction of shifted loci can vary (Figure 2a). For each biopsy, we plot the cumulative *p*-value distributions for C and AC loci. The open circles mark the fraction of eligible loci called shifted. In the dMMR biopsy, shifts were widespread in both repeat classes and more frequent at C loci. In the pMMR biopsy, we detected shifts at few C loci and no AC loci.

**Figure 2:**
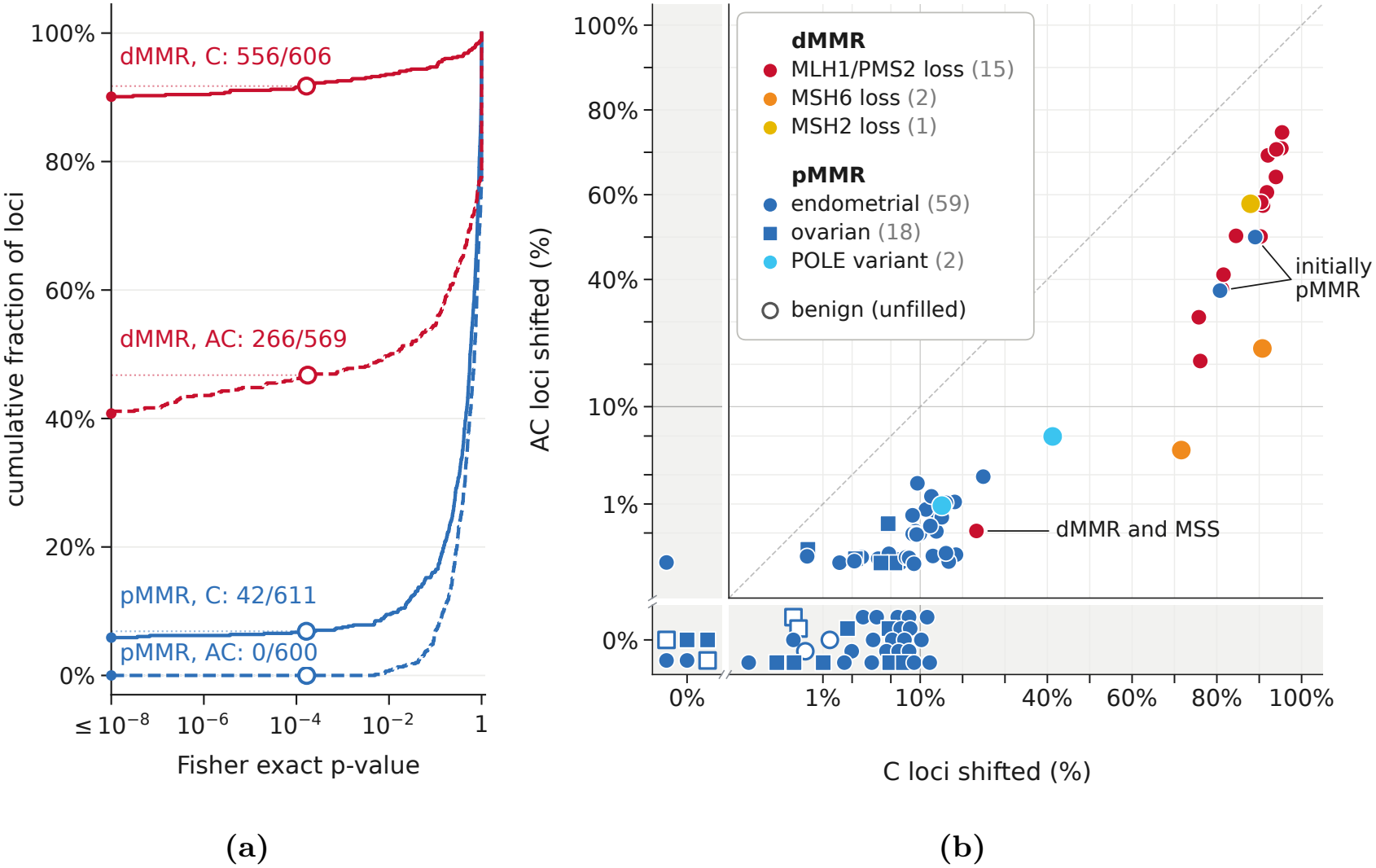
Paired repeat-length changes across biopsies. **(a)** Cumulative distributions of one-sided Fisher *p*-values over the eligible C (solid) and AC (dashed) loci of one pMMR and one dMMR biopsy. Open circles mark the fraction of loci called shifted at *p ≤* 0.1*/M*, where *M* is the number of eligible loci in that biopsy and repeat class. Filled circles at the left pool *p ≤* 10^*−*8^. **(b)** For each of the 97 biopsies, the plot shows the percentage of eligible, informative loci called shifted, separately for C and AC repeats. A locus was informative if it was called shifted in at least one biopsy. Colors indicate the initial IHC call or a *POLE* variant. Biopsies with undetermined IHC are grouped with pMMR. The two blue points labeled “initially pMMR” were reclassified as dMMR after re-review identified MLH1/PMS2 loss. The third labeled biopsy was dMMR by IHC and MSS by STORM. Circles mark endometrial biopsies and squares mark ovarian biopsies. Open symbols indicate benign pathology. Axes are logarithmic below 10% and linear above; shaded strips hold biopsies with no shifted loci in that repeat class.

We defined a locus as **informative** if we detected a shift in at least one biopsy. Across the cohort, 202 loci had no detected shift in any biopsy. Of these, all three C loci and 71% of the 199 AC loci were shorter than 14 bp in the reference genome (Supplementary Figure S4). The informative set comprised 627 C and 431 AC loci. For each biopsy, we calculated the C-shift proportion and AC-shift proportion by dividing the number of shifted loci by the number of eligible and informative loci in each repeat class (Figure 2b).

C-shift proportions separated the 97 biopsies into two groups: 78 biopsies at 0–41% and 19 at 72–95% (Figure 2b). AC-shift proportions overlapped slightly between the groups, ranging from 0 to 5% in the first group and from 4 to 75% in the second. We used the separation in C-shift proportions to make the STORM calls, classifying biopsies in the lower group as **MSS** and those in the higher group as **MSI-H**.

### 2.3 C repeats change differently in MSS and MSI-H biopsies

Having counted the loci that shifted in each biopsy, we next estimated which germline alleles changed at each locus and by how many repeat units. We used an allele-resolved model that accounted for copy number and tumor fraction, because both change the share of molecules at each length: normal cells in the biopsy add molecules of germline length, and the tumor may carry extra or fewer copies of either allele (Methods, Sections 4.9 and 4.10). In MSS biopsies, repeat-length changes affected few C loci. At most of these loci, the change was confined to a single allele. In MSI-H biopsies, most C loci changed, often at both alleles. In both groups, contractions far outnumbered expansions. Among biopsies with at least 50 changed C alleles, most changed alleles in MSS biopsies contracted by one repeat unit, whereas in MSI-H biopsies about two-thirds contracted by two or more units (Figure 3a).

**Figure 3:**
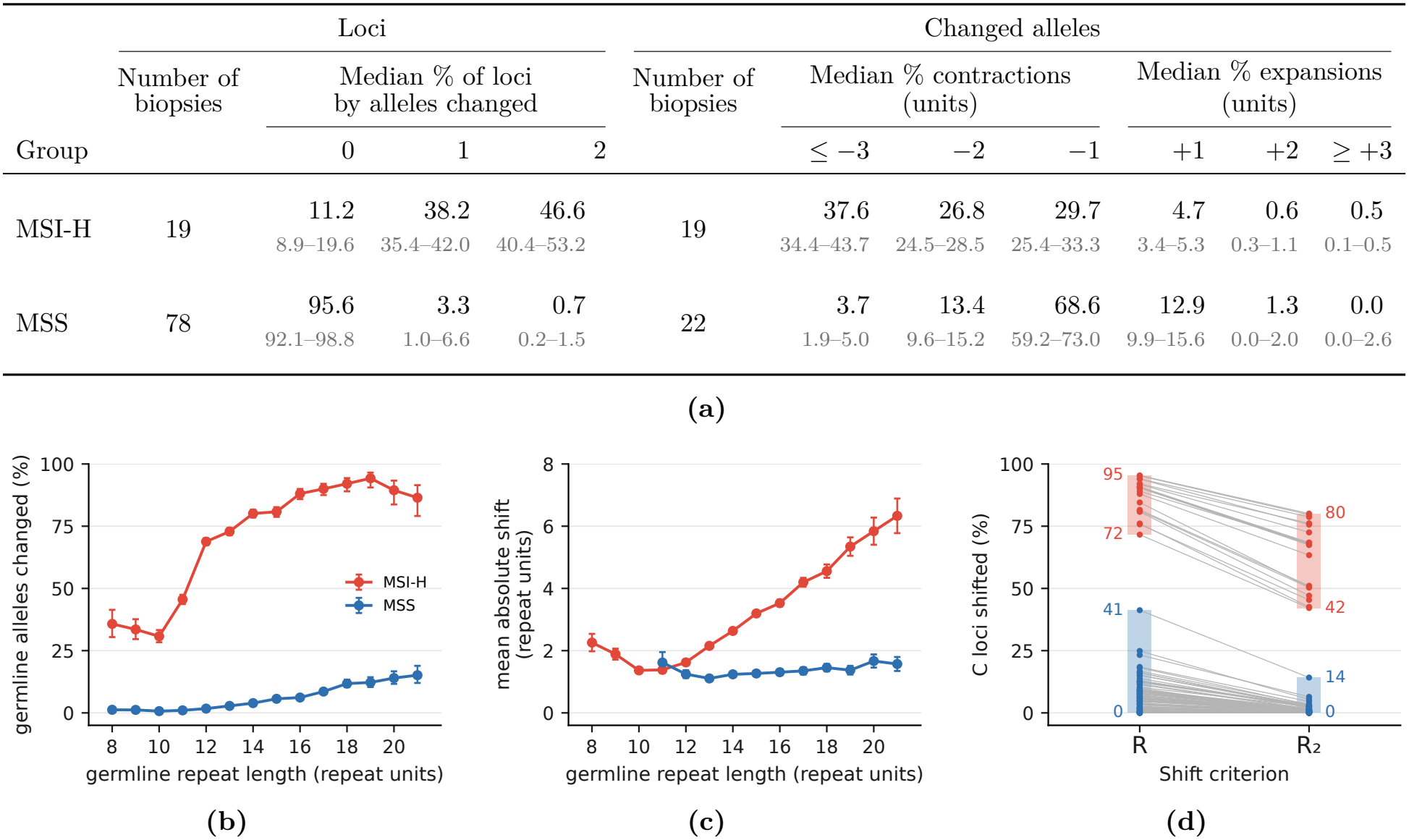
Germline allele changes at C loci in MSI-H and MSS tumors. **(a)** Loci by the number of changed germline alleles, and changed alleles by shift direction and size in repeat units, by group. Cells give the median across biopsies with the interquartile range beneath. The changed-allele columns include only biopsies with at least 50 changed alleles. **(b)** Proportion of C germline alleles with an inferred change, binned by germline repeat length. **(c)** Mean absolute shift of changed C alleles binned by germline repeat length. Bars show 95% Wilson intervals for the proportion of alleles changed in (b) and ±1.96 standard errors around the mean absolute shift in (c). Bins with fewer than 50 alleles in (b), or 50 changed alleles in (c), are not shown. **(d)** Each line connects one biopsy’s C-shift proportions under *R* and *R*_2_, with *R*_2_ counting only shifts of two or more units. Blue points indicate MSS and red points indicate MSI-H. Bars span the observed range in each group at each column. The corresponding AC results are in Supplementary Figure S5.

In both groups, longer germline repeats changed more often (Figure 3b). In MSS biopsies, changes remained small across repeat lengths, whereas in MSI-H biopsies longer repeats also underwent larger changes. Among changed alleles, the mean absolute change at each repeat length ranged from 1.1 to 1.7 repeat units in MSS biopsies and from 1.4 to 6.3 units in MSI-H biopsies (Figure 3c).

The higher frequency of multi-unit shifts in MSI-H biopsies led us to ask whether those shifts alone could distinguish the two groups. We repeated the paired test using *R*_2_, the fraction of molecules whose repeat length was more than one repeat unit from the nearest germline length (Methods, Section 4.8). Under *R*_2_, C-shift proportions were 0–14% in MSS biopsies, with most below 1%, and 42–80% in MSI-H biopsies (Figure 3d). The gap between the groups was nearly as wide as under *R*. Including single-unit shifts increased the median number of shifted C loci detected per MSS biopsy from 5 with *R*_2_ to 35 with *R*.

### 2.4 STORM detects clones at low tumor fractions

When we included single-unit shifts, we detected C-repeat shifts in nearly all biopsies, including those classified as MSS. We simulated dilution of biopsy DNA with matched blood DNA to determine how low the tumor fraction could fall before we could no longer reliably detect the tumor signal. To express each dilution as a tumor fraction, we first needed to estimate the purity of the original biopsy. We estimated purity from the excess of non-germline molecules at shifted C loci in the biopsy relative to the matched blood, accounting for copy numbers inferred by the allele-resolved model (Methods, Section 4.11). We derived starting tumor fractions for 87 of the 97 biopsies, including 68 of the 78 MSS biopsies and all 19 MSI-H biopsies (Supplementary Results, Section S2). These estimates ranged from 19% to 99%, with a median of 60%.

We simulated a dilution series for each of the 87 biopsies (Methods, Section 4.12). At each tumor fraction, we sampled 600 C loci with 300 molecules per locus from the mixture and another 300 from matched blood. The **count test** identified samples in which the paired test called at least three C loci shifted. After dilution, individual loci may show only a small excess of *R* over matched blood. To detect these smaller shifts in aggregate, the **sum test** added the differences in *R* fraction across all sampled loci and compared the sum with that expected from sampling variation alone. We called the clone detected if the sample passed either test. In simulations without tumor DNA, 0.10% of samples met this criterion. For each biopsy, the detection limit was the lowest tumor fraction at which we detected the clone in 90% of simulated samples.

Before comparing detection limits across the cohort, we use two biopsies to illustrate how sparse and widespread shifts can favor different tests. The count test had the lower detection limit in the MSS biopsy with sparse shifts (Figure 4a), whereas the sum test had the lower limit in the MSI-H biopsy with widespread shifts (Figure 4b). Across the 87 biopsies in the dilution simulations, those with higher C-shift proportions generally remained detectable at lower tumor fractions (Figure 4c). At the low end of the range of C-shift proportions, the count test usually had the lower detection limit. The median tumor fraction needed for reliable detection was 0.50% for MSI-H biopsies and 8.3% for MSS biopsies (Figure 4d).

**Figure 4:**
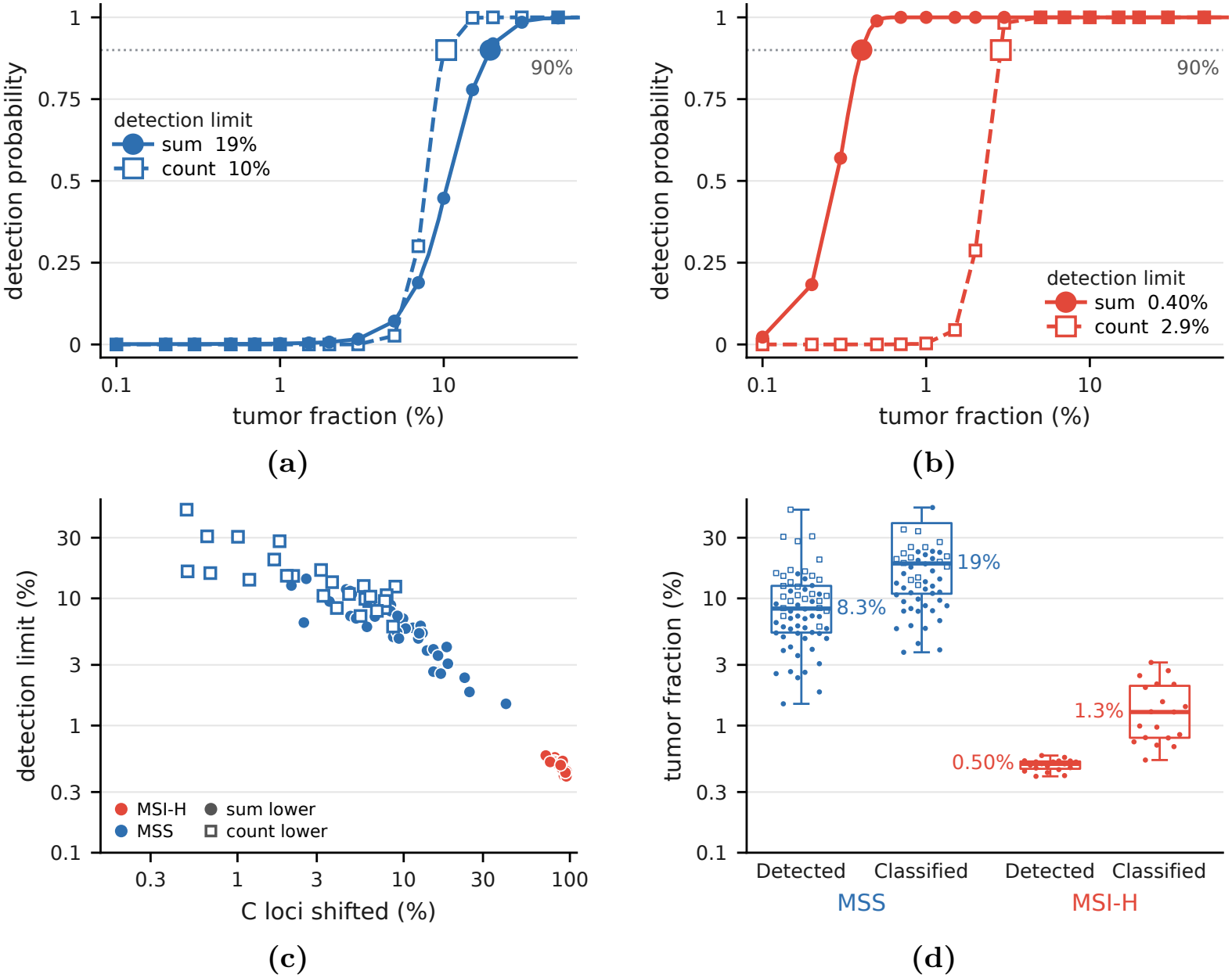
Detecting and classifying tumor DNA under simulated dilution. Each biopsy with a tumor-fraction estimate was mixed in silico with its matched blood and resampled to 600 C loci with 300 molecules per locus. Detection requires either the sum test or the count test to pass. **(a)** Detection probability against tumor fraction for the sum test (solid line, filled circles) and the count test (dashed line, open squares) in an MSS biopsy with few changed loci. The dotted line marks 90% detection probability. The key gives each test’s detection limit, where its curve crosses 90%. **(b)** The same for an MSI-H biopsy. **(c)** Combined detection limit of each of the 87 biopsies against its C-shift proportion. Circles indicate a lower limit for the sum test and squares indicate a lower limit for the count test. Two MSS biopsies that never reached 90% are not shown. **(d)** Each point marks the lowest tumor fraction at which 90% of a biopsy’s simulated samples were detected or correctly classified. In all four columns, each biopsy retains its symbol from (c), a filled circle if the sum test had the lower detection limit or an open square if the count test did. Boxes span the middle 50% of limits. Two MSS detection limits and 16 MSS classification limits were never reached.

We then evaluated how low the tumor fraction could fall while we could still reliably classify a biopsy as MSI-H or MSS. Multi-unit shifts were more frequent in MSI-H biopsies, so we measured their share of the total shift signal in samples detected by the sum test. We calculated this share, *Q*, by dividing the summed excess of *R*_2_ by the summed excess of *R* (Methods, Section 4.12). *Q* was higher in MSI-H biopsies (Supplementary Figure S6). When *Q* was significantly above or below a reference value of 0.38, we classified the sample as MSI-H or MSS, respectively. In the undiluted biopsies, every classification agreed with the group assigned from the biopsy’s C-shift proportion, although 11 detected MSS biopsies remained unclassified. Under dilution, the median tumor fraction needed for correct classification in 90% of simulated samples was 1.3% for MSI-H biopsies and 19% for MSS biopsies (Figure 4d). In both groups, we could still reliably detect the clone at tumor fractions below those required for reliable classification.

### 2.5 C-shift classification agrees with immunohistochemistry

For the 68 biopsies with clinical mismatch-repair staining, we compared the initial IHC calls with the MSI-H and MSS calls we assigned from C-shift proportions. Eighteen biopsies showed loss of one or more mismatch-repair enzymes on initial staining and were called dMMR. The other 50 retained expression of the enzymes tested and were called pMMR. By histology, 17 of 35 endometrioid adenocarcinomas, 0 of 17 serous carcinomas, and 1 of 16 biopsies with other endometrial histologies were dMMR by IHC.

Of the 19 biopsies classified as MSI-H by STORM, 18 were endometrioid adenocarcinomas and one was a dedifferentiated endometrial carcinoma. Two of these biopsies showed isolated loss of MSH6 by IHC. Despite widespread C shifts, their AC-shift proportions were among the three lowest in the MSI-H group (Figure 2b). All 29 biopsies without IHC results, mostly serous carcinomas or benign, were MSS by STORM. Of the 68 stained biopsies, 65 showed the expected pairing of dMMR with MSI-H or pMMR with MSS. Among the 18 biopsies initially called dMMR by IHC, 17 were MSI-H by STORM and one was MSS. Among the 50 initially called pMMR, 48 were MSS and two were MSI-H. The initial discordance between IHC and STORM (4.4%) was similar to the 4% reported for IHC and PCR-based MSI testing in endometrial cancer (Riedinger et al., 2024).

We requested repeat staining and pathology review of the three discordant biopsies. In the two MSI-H biopsies initially called pMMR, repeat staining showed loss of MLH1 and PMS2, and the pathologist revised both calls to dMMR. In the third biopsy, repeat staining confirmed dMMR, while STORM classified the biopsy as MSS. Its MSI score and mutation burden from whole-genome sequencing both fell within the ranges observed in MSS biopsies (Methods, Section 4.13; Supplementary Results, Section S1). After re-review, 67 of the 68 stained biopsies showed the expected pairing of repair status and microsatellite instability.

We also requested pathology review of a concordant biopsy with an unusually high proportion of shifted C loci. STORM classified this endometrioid adenocarcinoma as MSS, and staining indicated pMMR (B10 in Supplementary Table S2). Shifts affected 250 of 606 eligible and informative C loci (41%, Figure 2b), the highest proportion in the MSS group. Repeat staining confirmed pMMR. The shifts themselves followed the MSS pattern: most changed alleles shifted by a single repeat unit, and at most affected loci the change was confined to one allele. This biopsy carried the pathogenic P286R variant in *POLE*, which encodes the catalytic subunit of DNA polymerase epsilon (Parkash et al., 2019; León-Castillo et al., 2020). A second MSS biopsy carried the same variant and had a C-shift proportion of 15% (Supplementary Results, Section S1).

Repeat staining brought two of the three initially discordant biopsies into agreement with STORM. In the remaining biopsy, whole-genome sequencing supported the MSS classification.

## 3 Discussion

STORM complements mismatch-repair staining by measuring microsatellite instability directly. The value of combining staining with molecular MSI testing is established in colorectal cancer, where the methods usually agree and discrepancies can expose misclassifications by either test (Guyot d’Asnières de Salins et al., 2021). In endometrial cancer, however, conventional molecular assays can miss a substantial fraction of repair-deficient tumors, and CAP recommends staining when assessing patients for checkpoint inhibitor therapy (Dedeurwaerdere et al., 2021; Nero et al., 2026; Bartley et al., 2022). In our cohort, the proportion of C loci shifted relative to matched blood separated MSI-H from MSS biopsies by a wide margin (Figure 2b). All 29 biopsies without staining, mostly serous carcinomas or benign, fell in the MSS group. After re-review, 67 of the 68 stained biopsies showed the expected pairing of repair status and MSI status. In the remaining biopsy, repeat staining confirmed dMMR, while the MSI score and mutation burden from whole-genome sequencing both supported the MSS call.

MSS and MSI-H tumors differed both in how many repeats changed and in the size and allelic pattern of those changes. By suppressing slippage during amplification, we could resolve single-unit changes that PCR stutter can obscure (Wang et al., 2022). These single-unit shifts accounted for most C-repeat changes in MSS tumors. In MSI-H tumors, C-repeat changes were widespread and often took the form of multi-unit contractions involving both alleles. These contractions became even larger at longer germline repeat lengths, while MSS shifts remained close to a single unit. The two MSI-H tumors with isolated MSH6 loss had low AC-shift proportions despite widespread C shifts, in agreement with previous reports (Gallon et al., 2025). One *POLE*-mutant tumor had the highest proportions of shifted C and AC loci in the MSS group, consistent with a contribution from polymerase dysfunction to repeat mutation (Chung et al., 2021). Despite this high burden, its C-repeat changes retained the MSS pattern. Most changed alleles shifted by a single unit, and most affected loci showed a change at only one allele.

In our dilution simulations, we could detect a tumor’s repeat-length changes at lower tumor fractions than we needed to classify it as MSI-H or MSS. For MSI-H biopsies, the median tumor fractions were 0.50% for detection and 1.3% for classification (Figure 4d). MSS biopsies had fewer shifted C loci and required higher tumor fractions for both, with medians of 8.3% for detection and 19% for classification. In our simulations, measuring more C loci or more molecules per locus allowed us to detect and classify biopsies at lower tumor fractions (Supplementary Table S3). These results suggest that menstrual effluent, a noninvasive source of DNA, merits study for MSI assessment in endometrial cancer (Vlasac et al., 2025).

The pattern of changes across loci also carries information about a tumor’s identity and ancestry. Somatic repeat mutations have been used to reconstruct cell lineages in both malignant and healthy tissues (Tao et al., 2021), suggesting that a repeat profile could serve as a fingerprint for following an individual tumor or another somatic clone across samples. The much larger pool of genomic A repeats (Shortt et al., 2020) offers a way to expand the panel and could give each fingerprint more distinguishing features. Once a tumor has been profiled, it may be possible to look for those same repeat-length changes in circulating DNA to detect residual disease.

## 4 Methods

### 4.1 Patients and specimens

Patients presenting to the Department of Obstetrics and Gynecology at Long Island Jewish Medical Center, Northwell Health, with suspected endometrial or ovarian cancer were enrolled prospectively between October 2018 and February 2023. The cohort included all 97 patients enrolled during this period who had paired blood and biopsy samples (79 endometrial and 18 ovarian; Supplementary Table S1). The study was approved (TAP#1805) by the Northwell Health IRB and the Northwell Health Biospecimen Repository Committee on Tissue Governance and Protocol Support, and all patients gave informed consent. Ninety-five patients underwent total hysterectomy with bilateral salpingo-oophorectomy, and two underwent excision of a mass only. Biopsies were collected at surgery from the primary lesion in 91 patients and from a metastasis or other site in six. Final pathological diagnoses were made by gynecological pathologists.

Peripheral blood (10–20 mL) was drawn prior to surgery in Cell-Free DNA BCT tubes (Streck). Within 24–48 h, peripheral blood mononuclear cells (PBMCs) were isolated by Ficoll-Paque Plus density-gradient centrifugation in Leucosep tubes (Greiner), washed and cryopreserved in CryoStor CS10 (BioLife Solutions) in liquid nitrogen. Genomic DNA was extracted from thawed PBMCs with the DNeasy Blood & Tissue Kit (Qiagen). Biopsies were transported from surgery on cold packs in HypoThermosol (BioLife Solutions), snap-frozen in liquid nitrogen and stored at *−*80^°^C. Frozen biopsies were ground to a powder under liquid nitrogen and genomic DNA was extracted with the DNeasy Blood & Tissue Kit. DNA yield and purity were measured on a NanoDrop ND-1000 spectrophotometer.

Mismatch-repair status was taken from routine clinical immunohistochemistry (IHC) for MLH1, PMS2, MSH2 and MSH6 performed by Northwell Health pathology. An enzyme was scored as lost when tumor nuclei showed no staining while internal control cells (stroma or lymphocytes) stained positively. IHC results were available for 68 patients. Northwell repeated the staining for four biopsies. The reviewing pathologist knew the STORM results.

### 4.2 STORM library preparation

All 194 libraries (97 blood and 97 biopsy) were prepared with the panel-enrichment protocol for biological samples described by Wang et al. (2022), which lists the adapter, primer and capture-probe sequences, with some modifications. For each library, 1 *µ*g of genomic DNA was fragmented, end-repaired and A-tailed with the NEBNext Ultra II FS kit (New England Biolabs), with fragmentation for 8 min at 37^°^C, resulting in approximately 80% of fragments between 100 and 600 bp. Fragments were ligated to modified forked adapters carrying a 10-nt degenerate template tag. In the sequenced orientation, A, G and T predominated at each tag position. Because fragmentation was random, molecules with the same template tag could also be distinguished by their genomic start and end positions. Target loci were enriched by hybridization capture with two custom xGen panels (IDT), one targeting the 630 C loci and one the 630 AC loci, following the manufacturer’s protocol with a 4-h hybridization.

Captured DNA underwent partial bisulfite conversion with the EZ DNA Methylation-Direct kit (Zymo Research) at 55^°^C for 10 min. Each converted template was then copied by 20 cycles of linear amplification with a primer carrying a 15-nt degenerate first-copy tag. A, C, G and T occurred at each tag position. One further cycle with a second oligonucleotide added the opposite adapter. Fragments of 300–600 bp were selected and amplified using 14–18 cycles of PCR.

### 4.3 Sequencing and read processing

Libraries were sequenced with paired-end 151-bp reads and dual 8-nt indexes on a MiSeq (113 libraries, 22 runs), a NextSeq 550 (57 libraries, 7 runs) or a NextSeq 1000/2000 (24 libraries, 3 runs; Illumina). The pipeline located the adapter sequence in each mate, extracted the template tag from the second read and the first-copy tag from the first read, and wrote both tags into the read name. Read pairs were discarded if either read was 119 nt or shorter or if the adapter sequence was not found.

Because partial bisulfite conversion leaves the strand of origin ambiguous, each read pair was aligned four times with Bowtie2 v2.4.5 (Langmead and Salzberg, 2012): reads converted in silico in two orientations (read 1 C→T and read 2 G→A, or the reverse) were each aligned to C→T- and G→A-converted copies of GRCh38. Secondary, supplementary, duplicate and QC-failed alignments were excluded, and for each read pair the best of the four alignments was kept, ranked by proper pairing, number of mapped mates and summed alignment score. The original read sequences were restored in the merged alignments, which were coordinate-sorted and indexed with SAMtools. At each locus, reads were grouped by template tag. Distinct pairs of fragment start and end positions could identify separate templates within a tag group. Within each template, reads sharing a first-copy tag were grouped into a first copy. A single first copy was sufficient for a template to be called.

### 4.4 Template quality criteria

A sequencing error in a template tag can make reads from one molecule appear to come from two. We therefore excluded a template if another tag at the same locus differed from it at a single position and was supported by more reads. This removed 16.7 million of 93.7 million templates (17.8%). Within each template, we applied the same rule to first-copy tags and excluded flagged branches from the technical-error estimate (Methods, Section 4.5).

We required at least 95% of each template’s reads to agree with its modal repeat length. We allowed at most four mismatches to the expected motif after conversion. In a C repeat, we expected C or T at each position. In an AC repeat, we expected A at the A positions and C or T at the C positions.

We measured disruption after conversion by the longest residual repeat run, counting single-base runs in bases and dinucleotide runs in repeat units. Neither type of run could exceed 5 (Supplementary Figure S1). In C repeats, these were usually runs of C or T; in AC repeats, they were usually runs of AC or AT. When a repeat contained more than 10 C and T bases combined, each had to account for at least 15% of that total. Each retained template contributed one length call to the distribution at its locus.

### 4.5 Residual technical-error estimation

The template tag and fragment endpoints identified the original molecule. Within each template, the first-copy tags identified the independent copies synthesized during linear amplification. Reads from different first-copy branches of the same molecule should give the same repeat length. Disagreement therefore reflects error introduced during copying, amplification, or sequencing.

We estimated error across all residual run lengths using templates with no detected tag error and at least two usable first-copy branches. We omitted the other template filters (Methods, Section 4.4) and excluded locus 1047 because of capture bias. Among templates with a longest residual repeat run of 2 to 5, 24.9 million C-repeat templates contributed 4.59 billion cross-branch read-pair comparisons, and 17.6 million AC-repeat templates contributed 2.80 billion.

For each template, we compared every pair of reads from different first-copy branches and recorded the fraction of pairs with different repeat-length calls. We averaged these fractions across templates with the same repeat class and longest residual repeat run, giving each template equal weight. Assuming that one read in each disagreeing pair had an incorrect length call, we estimated the error rate per read as half the mean disagreement rate.

For each repeat class, we used the error rate per read at a longest residual repeat run of 5, the maximum allowed in the final dataset, as the error ceiling. The ceilings were approximately 1.7 *×* 10^*−*3^ for C repeats and 3.7 *×* 10^*−*3^ for AC repeats. We also retained templates with a single first-copy branch. Because these templates provided no independent copy for comparison, we used the corresponding ceiling to estimate their length-calling error (Results, Section 2.1).

### 4.6 Length correction

The probability that a template is observed depends on its repeat length, so raw length counts over-represent short alleles. We corrected for this with a per-library length-loss factor for each potential repeat length *L* (0–99 bp), computed separately for C and AC repeats. The factor helps to correct for two effects that both grow with repeat length: a read is less likely to span the full microsatellite together with its flanking sequence, and the template is more likely to fail the disruption criteria above by chance. Using the library’s read-length distribution, we calculated a weighted count of placements that span a repeat of length *L* and its flanks, then divided by the corresponding count at *L* = 0. To estimate the probability of passing the disruption criteria, we simulated 10,000 repeats of each length, using the library’s measured conversion rate as the probability of conversion at each C. We multiplied the fraction that passed by the relative placement count to obtain the length-loss factor. At each locus, we divided the count at each length by its factor and normalized the corrected counts to obtain repeat-length proportions.

For analyses based on molecule counts, we corrected the counts at the two most abundant blood lengths separately, dividing each by its own length-loss factor. We pooled the raw counts at all other lengths and divided that total by the mean of their factors, weighted by the raw count at each length. We rescaled the three corrected counts to sum to the observed template total.

### 4.7 Inferring microsatellite genotypes from blood

At a diploid single-nucleotide site, the four bases give ten possible genotypes, four homozygous and six heterozygous. At a microsatellite, each allele is specified by an integer length in base pairs, and a blood sample can contain templates of several lengths at the same locus. A second observed length may represent a second germline allele or arise from baseline instability at a homozygous locus. We labeled the most abundant length in the corrected blood distribution A and the second most abundant B.

We used the length-corrected blood counts to compare two possible genotypes. If both lengths were germline alleles (AB), we expected half the templates at A or B to have length B (probability 0.5). If A was the only germline length (AA), B was expected only at the background frequency of repeat instability. We used these probabilities in binomial models of the B count among templates at A or B.

We estimated baseline instability by asking how often a blood template differed from length A at loci that appeared homozygous. Using length-corrected counts, we required B to account for less than 10% of A+B and lengths other than A to account for less than 20% of all templates at the locus. Across the 58,875 sample–locus pairs that met both criteria, we pooled the counts at A and the counts at all other lengths. We added one to each pooled count and calculated the fraction outside A. The homozygous genotyping model used this single fraction (0.0235) throughout the cohort. The allele-resolved model estimated a separate blood baseline for each sample and locus (Methods, Section 4.9).

We calculated the log-likelihood ratio of AB to AA from the observed B count. An AB call required a value of at least +13.8 nats and an AA call a value of at most *−*13.8 nats. Either call also required a majority of the corrected blood counts to fall at the proposed germline lengths (A and B for AB, A alone for AA). Otherwise, the genotype was unknown. Across the 97 blood samples and 1,260 loci, we called 57,422 sample–locus pairs heterozygous and 56,712 homozygous. The remaining 8,086 were unknown.

### 4.8 Paired tests of non-germline repeat lengths

At each locus, we asked whether the fraction of molecules at non-germline lengths was higher in the biopsy than in matched blood. We used the blood genotype to define the germline channel G in both samples. At homozygous loci, G = A. At heterozygous loci, G = A + B. All remaining molecules contributed to R. We calculated the R fraction in each sample from the length-corrected counts (Methods, Section 4.6).

To be **eligible** for the paired test, a locus had to have more than 20 measured molecules in both the biopsy and its matched blood. In blood, the absolute genotype log-likelihood ratio also had to exceed 13.8 nats and the R fraction had to be below 0.2.

At each eligible locus *i*, we compared the G and R counts in blood and biopsy using a one-sided Fisher exact test. For each sample *s* (blood *b* or biopsy *t*), we multiplied the corrected R fraction *d*_*si*_ by the observed template total *n*_*si*_ and rounded to obtain the R count *x*_*si*_. The G count was *n*_*si*_ *− x*_*si*_. Under the null hypothesis of equal R fractions, we conditioned on the combined R count *k*_*i*_ = *x*_*bi*_ + *x*_*ti*_ and calculated the probability of observing at least *x*_*ti*_ R molecules in the biopsy.

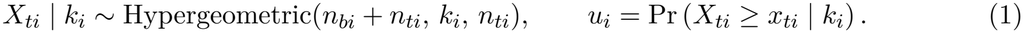

We set the shift cutoff separately for C and AC repeats in each biopsy. If *M*_*jm*_ loci were eligible in biopsy *j* and repeat class *m*, we called locus *i* shifted when

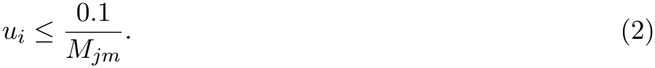

We chose this cutoff to keep the expected number of false shift calls across those loci at or below 0.1, even if the loci were correlated.

To test for larger shifts, we used R_2_, the length-corrected fraction of molecules whose repeat lengths lay more than one repeat unit from the nearest germline length. We tested for an increase in R_2_ from matched blood to biopsy using the same one-sided Fisher test. We called loci that passed the same cutoff R_2_-shifted.

### 4.9 Allele-resolved model

The paired test identified loci that shifted. To infer which germline alleles shifted and by how many repeat units, we developed an allele-resolved model that accounts for copy number and tumor fraction.

#### Expected template coverage and GC correction

To evaluate possible copy states, we first needed an estimate of how many templates to expect at each locus in each sample. We estimated this baseline from paired blood and biopsy samples, accounting for sample depth, locus-specific recovery, length-dependent loss, and GC content. We fit a separate coverage model for each combination of coverage batch and repeat class. We modeled the initial expected template count for sample *s* at locus *l* as

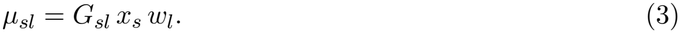

Within each batch and repeat class, samples shared the same locus recovery weights *w*_*l*_. Each sample had its own depth *x*_*s*_, its mean template count across loci of that repeat class. The factor *G*_*sl*_ accounted for length-dependent loss at that locus in that sample. We calculated it by dividing the total observed template count at the locus by the sum of the loss-corrected counts across repeat lengths.

We first estimated the locus recovery weights from blood counts by Poisson maximum likelihood. We used the resulting expected counts to identify outlying observations, then refit the weights with those observations excluded. Each refit updated the expected counts, so we reassessed the exclusions before the next fit. We excluded sample–locus observations with an absolute Pearson residual greater than 5. To calculate the residuals, we used the count variance 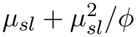, estimating the dispersion *ϕ* separately at each fit within each batch and repeat class. When at least 25 templates were expected, we also excluded observations whose count was at or below the larger of 5 templates and 2% of the expected count. We stopped when no locus weight changed by more than 0.1% or after 20 iterations.

To correct for the remaining effect of GC content on coverage, we compared observed and expected template counts across loci, separately for each blood and biopsy sample and each repeat class. We included loci with at least 10 observed templates and an expected count of at least 1. At these loci, we fit a LOWESS curve to the log ratio of observed to expected counts, log(*Y*_*sl*_*/µ*_*sl*_), as a function of locus GC content. We used a smoothing span of 0.3 and three robustifying iterations. We exponentiated the fitted curve to obtain GC correction factors and scaled them to average one within each sample and repeat class. We then multiplied the length-loss factors by the GC correction factors and refit the locus recovery weights using the blood counts.

With the updated locus weights, we refit each sample’s GC curve to log[*Y*_*sl*_*/*(*x*_*s*_*w*_*l*_)] and again exponentiated and normalized the fitted values. The expected template count at each locus was the product of the sample depth, the blood-derived locus weight, the length-loss factor, and the updated GC correction. For each sample, we rescaled the expected counts so that their mean across both repeat classes matched the observed mean. These counts set the coverage scale for estimating the baseline rate in blood and evaluating candidate copy states in the biopsy.

#### Baseline rate in blood and its uncertainty

To account for repeat-length variation already present in blood, we estimated a baseline rate *ε* at each locus in each blood sample. In the model, a template from a germline allele remains in its starting length channel with probability 1*−ε* and moves to one of the other two channels with total probability *ε*, before accounting for length-dependent loss. Using the germline genotype inferred in Section 4.7, we compared the blood counts predicted at each candidate value of *ε* with the observed counts. This gave us a blood baseline for evaluating repeat-length changes in the matched biopsy.

A and B each represent one repeat length, whereas R pools all other lengths. We therefore gave R twice the weight of either single-length channel. Of the probability *ε* that a template leaves A or B, one third goes to the other single-length channel and two thirds to R. These probabilities enter the transition matrix

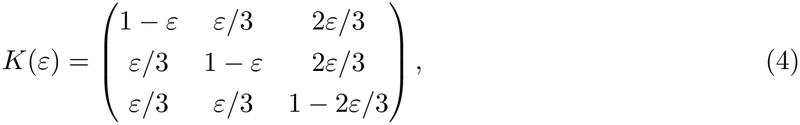

where rows give the source channel and columns give the observed channel, both in the order A, B, R. A template from R moves to A or B with probability *ε/*3 for each destination. We applied the same matrix to germline copies and candidate tumor copies. At a heterozygous locus, the diploid blood genotype contributes one copy each to A and B, giving the germline state **b** = (1, 1, 0). At a homozygous locus, both copies contribute to A, giving **b** = (2, 0, 0). For each candidate value of *ε*, we applied the transition matrix to **b**, multiplied each channel abundance by its blood length-loss factor *a*_*k*_, and normalized to obtain the expected fraction of blood templates in each channel:

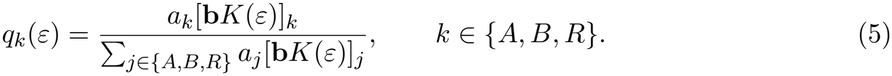

We multiplied these fractions by the expected blood coverage at the locus to obtain the expected channel counts. At homozygous loci, we pooled B and R into one non-germline channel in both the observed and expected counts. We then evaluated the Poisson likelihood of the observed counts for each candidate value of *ε*.

We set the range of *ε* as follows. We first used the blood counts at each locus in each sample to bound the non-germline fraction. We divided each channel count by its length-loss factor and rescaled the corrected counts to preserve the observed total. At homozygous loci, A gave the germline count *S* and B+R gave the non-germline count *D*. At heterozygous loci, *S* was A+B and *D* was R. We used the 0.001 and 0.999 quantiles of a Beta(1 + *D*, 1 + *S*) distribution as the lower and upper bounds on the non-germline fraction.

We then used the blood genotype to convert these bounds to a range of *ε* values. At homozygous loci, every transition out of A leads to a non-germline length. The non-germline fraction therefore equals *ε*, and its bounds apply directly. At heterozygous loci, a transition between A and B stays within the germline lengths. Only transitions into R contribute to the non-germline fraction, which is 2*ε/*3. We therefore multiplied both bounds by 3*/*2 at heterozygous loci. We restricted the range to 10^*−*6^ through 0.5 and evaluated 100 equally spaced values of *ε* within the resulting interval.

At each locus, we assigned equal prior weight to all grid values of *ε*. We then normalized their blood likelihoods to sum to one, giving greater posterior weight to values better supported by the blood counts. For each candidate tumor model, we evaluated the biopsy likelihood at every grid value and averaged those likelihoods using the posterior weights from matched blood, so uncertainty in the blood baseline carried through to the inference of tumor-specific changes.

#### Candidate tumor states and prior weights

At each locus in each biopsy, we enumerated the possible allocations of up to six tumor copies among the A, B, and R channels. Each candidate state **s** = (*s*_*A*_, *s*_*B*_, *s*_*R*_) gives the number of copies in each channel. At heterozygous loci, *s*_*A*_ and *s*_*B*_ count copies at the two germline lengths, and *s*_*R*_ counts copies at all other lengths combined. At homozygous loci, only A represents a germline length, so we pooled B and R when evaluating the likelihood. We assigned prior weights to candidate tumor states according to their departure from the germline state.

We counted the copies lost from germline channels (*L*), the copies gained in those channels (*G*), and the copies gained in channels that were empty in the germline (*N*). We calculated the copy-change score as *C* = |*N − L*| + *G*. A copy gained in a previously empty channel thus offsets the penalty for one lost germline copy in this score, allowing a repeat-length shift without an additional copy-number penalty. We also counted the number of previously empty channels that gained at least one copy (*H*). We computed both scores before pooling B and R at homozygous loci. Each state received a prior weight

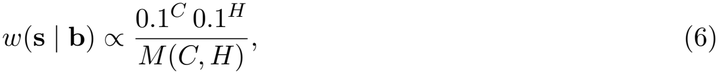

where *M* (*C, H*) is the number of blood–tumor state pairs with scores *C* and *H*, counted across both germline genotypes. The numerator favors smaller copy-change scores and fewer newly occupied channels. Dividing by *M* (*C, H*) distributes that weight equally among all pairs with the same scores. We combined these prior weights with the Poisson likelihood of the observed counts during fitting.

#### Biopsy likelihood and biopsy-level inference

To model the biopsy counts, we combined the expected coverage and the baseline-rate distribution from matched blood with candidate tumor copy states at each locus. We evaluated tumor fraction *f* from 0.01 to 0.99 in steps of 0.01 and the biopsy-wide copy-number scale *p* from 1.8 to 4.1 in steps of 0.1. At locus *i*, we weighted the germline copy state **b**_*i*_ by the fraction of normal cells and the candidate tumor state **s** by the fraction of tumor cells. The resulting copy abundances in the biopsy were

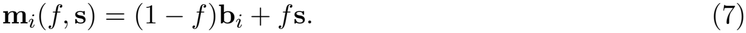

We calculated the expected template count at locus *i* by multiplying the expected coverage per copy, *µ*_*i*_*/p*, by the mean copy number in the mixture. Normal cells contributed two copies per cell and tumor cells contributed ∑_*j*_ *s*_*j*_. To divide the expected count among A, B, and R, we applied the transition matrix *K*(*ε*) to the mixture, multiplied each channel abundance by its biopsy length-loss factor *a*_*ik*_, and normalized across channels. The expected count in channel *k* was

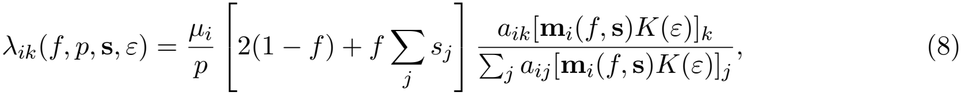

where *µ*_*i*_ is the expected biopsy coverage at the locus. At each locus, we evaluated the Poisson likelihood of the observed biopsy counts under each parameter set, pooling observed and expected B and R counts at homozygous loci. For each pair (*f, p*), we averaged the likelihood for each candidate tumor state over the *ε* grid using the posterior weights from blood. We then summed these averaged likelihoods across tumor states using their prior weights. The log of that sum gave the locus log-evidence *l*_*i*_(*f, p*).

At each locus, we compared the log-evidence for every (*f, p*) pair with the highest log-evidence at that locus. To limit how strongly a single locus could count against any pair, we calculated its contribution to the biopsy-wide score as

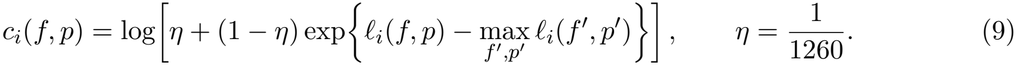

The best-supported pair at each locus incurred no penalty. The less support a pair had relative to that reference, the larger the penalty subtracted from its biopsy-wide score. The penalty from any one locus was at most log(1*/η*).

To estimate tumor fraction *f* and copy-number scale *p* for each biopsy, we summed the locus scores *c*_*i*_(*f, p*) for each candidate pair. A locus contributed to this sum if its absolute blood-genotype log-likelihood ratio was at least 13.8 nats, regardless of biopsy coverage or eligibility for the paired test. A median of 1,201 of the 1,260 panel loci contributed per biopsy (range 745–1,248). We chose the pair with the highest aggregate score as the biopsy’s estimates 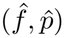.

With tumor fraction and copy-number scale fixed at their estimates for the biopsy, we calculated the posterior probability of each candidate copy state at each locus. We combined the state’s prior weight with its biopsy likelihood averaged over the blood-derived distribution of *ε*. We assigned the most probable state to the locus and used that assignment to infer how many alleles had shifted and by how many repeat units.

#### Locus-level state assignment and repeat-shift reconstruction

We counted a germline allele as shifted when the assigned tumor state showed the loss of a copy at that germline length and a corresponding gain at a non-germline length. If the tumor state retained both germline alleles and also contained non-germline copies, we could not determine whether those copies arose from one allele or both. For the allele-level summary, each such locus contributed one observation to the two-shift category (Methods, Section 4.10).

We assigned tumor lengths to shifted alleles using the two most frequent non-germline lengths in the biopsy’s corrected length distribution. When the allele of origin was ambiguous, we paired tumor and germline lengths to minimize the sum of the absolute length differences. If only one tumor length was available, we paired it with the closer germline length. For each assigned pair, we subtracted the germline length from the tumor length and expressed the difference in repeat units (1 bp for C and 2 bp for AC). Negative values indicated contraction and positive values indicated expansion.

### 4.10 Agreement between paired-test and model-based shift calls

We included a locus in a biopsy’s allele-level summary only when the paired test and the allele-resolved model agreed on whether it had shifted. To assess support for a model-based shift call, we compared the likelihood of the observed biopsy counts under two states: the assigned tumor copy state and the unchanged diploid germline state. We held the biopsy’s estimated tumor fraction and copy-number scale fixed in both calculations (Methods, Section 4.9).

For each baseline estimate, we calculated the Poisson log-likelihood of the observed biopsy counts under the assigned tumor state and subtracted the corresponding log-likelihood under the unchanged germline state. At homozygous loci, we pooled B and R in both the observed and expected counts before calculating this ratio.

Because the baseline rate at a locus can be uncertain when blood coverage is low, we asked whether the evidence for a shift held under both the patient’s own baseline estimate and an estimate that borrowed information from the cohort at the same locus. The patient’s estimate was the posterior mode of *ε* in matched blood. At blood depth *d*, the adjusted estimate gave weight *d/*(*d* + 100) to that mode and the remaining weight to the depth-weighted cohort mean at the locus. We reported a model call of one or two shifts only when the log-likelihood ratio was at least 13.8 nats under both baselines.

We reported a locus as shifted when it passed the paired-test cutoff (Equation 2) and the model gave a reportable shift call. We reported no detected shift when the paired test called no shift and the model assigned zero shifts. We withheld the locus from the allele-level summary if the two methods disagreed or the model returned a no-call. A model no-call meant that the model assignment was missing or that an assigned shift fell below the likelihood-ratio cutoff under either blood baseline.

Across the 627 informative C loci and 431 informative AC loci, 57,637 C and 35,008 AC biopsy–locus pairs were eligible for the paired test. For the allele-level summaries, we required the posterior mean of the blood baseline rate to be below 0.2. This excluded 2,121 C and 508 AC pairs. Of the remaining 55,516 C and 34,500 AC pairs, we withheld 1,004 C pairs (1.8%) and 465 AC pairs (1.3%) because the paired test and model disagreed or the model returned a no-call. The allele-level summaries included 54,512 C and 34,035 AC pairs.

### 4.11 Estimating tumor purity for simulated dilution

Tumor purity is the fraction of cells in a biopsy that are tumor cells. Sequencing counts molecules, so the tumor’s share of biopsy DNA depends on both purity and copy number. Across the genome, the tumor’s share of DNA equals its share of cells when tumor cells average two copies per locus and exceeds its share of cells when they average more. Genomic methods therefore estimate purity and ploidy separately (Carter et al., 2012; Bao et al., 2014). At a microsatellite where tumor and normal cells each carry two copies, the tumor’s share of molecules equals its share of cells. If one of the two tumor copies has shifted, tumor purity is twice the background-corrected fraction of molecules with the new length.

We used the copy states inferred in Section 4.9 and the shifts at C loci to estimate each biopsy’s purity. This estimate supplied the starting tumor fraction for the dilution simulations. We used only loci with concordant paired-test and model shift calls (Methods, Section 4.10) and one or more modeled non-germline copies. Let Δ_*i*_ = *d*_*ti*_ *− d*_*bi*_ denote the difference between the biopsy’s non-germline fraction and that of its matched blood (Methods, Section 4.8).

To convert the measured excess to purity, we needed two quantities from the modeled tumor state at each locus: the total number of copies, *C*_*i*_, and the number at non-germline lengths, *k*_*i*_. Summing the modeled copy counts in channels A, B, and R gave *C*_*i*_ = *A*_*i*_ + *B*_*i*_ + *R*_*i*_. At heterozygous loci *k*_*i*_ = *R*_*i*_; at homozygous loci B is not a germline length, so *k*_*i*_ = *B*_*i*_ + *R*_*i*_. Baseline variation in blood reduces the expected excess by a factor *α*_*i*_. For a mixture of normal cells with two copies and tumor cells with this copy state, Δ_*i*_ = *α*_*i*_*fk*_*i*_*/*[2(1 *− f* ) + *C*_*i*_*f* ]. Solving for *f* gives the per-locus estimate

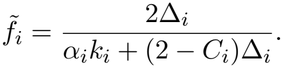

When tumor and normal cells both carry two copies at the locus, the estimate simplifies to 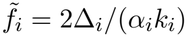. If one tumor copy has shifted, purity is twice the baseline-corrected excess, Δ_*i*_*/α*_*i*_. If both copies have shifted, purity equals that corrected excess.

The correction factor *α*_*i*_ follows from the transition probabilities in Section 4.9. At a heterozygous locus, a germline copy contributes to R with probability *d*_*bi*_, and a shifted copy contributes back to A or B with that same probability. Replacing a germline copy with a shifted copy therefore increases the expected non-germline signal by (1 *−d*_*bi*_) *−d*_*bi*_ = 1 *−* 2*d*_*bi*_. At a homozygous locus, only A is germline. A shifted copy contributes back to A with probability *d*_*bi*_*/*3, so the corresponding increase is (1 *− d*_*bi*_*/*3) *− d*_*bi*_ = 1 *−* 4*d*_*bi*_*/*3.

We converted the non-germline excess to tumor purity separately at each locus because copy states could differ among loci. The biopsy’s purity estimate, 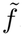, was the unweighted median of the per-locus estimates. We reported an estimate only for biopsies detected at native depth (Methods, Section 4.12).

### 4.12 Detection under simulated dilution

#### Simulated dilution

We simulated dilution of each biopsy with its matched blood to estimate two limits: the lowest tumor fraction at which STORM could reliably detect tumor DNA and the lowest at which it could reliably classify the biopsy as MSI-H or MSS. We simulated the 87 biopsies that met the detection and purity criteria described below. Each biopsy’s estimated purity was the starting tumor fraction for its dilution series.

At a two-copy locus, halving the tumor fraction halves the difference in non-germline fraction between the biopsy and its matched blood. At loci with a tumor copy number other than two, the share of molecules contributed by tumor cells also depends on copy number. To simulate dilution from the starting tumor fraction *f*_0_ to a target fraction *f*, we therefore calculated how much of the biopsy–blood difference each eligible C locus retained. If *d*_*bi*_ and *d*_*ti*_ are the non-germline fractions in blood and biopsy at locus *i* (Section 4.8), the expected fraction in the mixture was

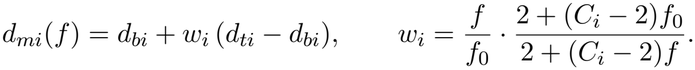

Here *C*_*i*_ is the modeled tumor copy number and *w*_*i*_ is the fraction of the original difference retained after dilution. At a two-copy locus, *w*_*i*_ = *f/f*_0_.

For each simulated sample, we drew *N* loci with replacement from the biopsy’s eligible, informative C loci where the paired test and the model agreed. At each locus, we simulated *D* molecules from the mixture and *D* from matched blood, drawing the non-germline count (R) in each from a binomial distribution with its respective non-germline fraction. We used the same dilution weight *w*_*i*_ to calculate the expected fraction of molecules more than one repeat unit from both germline alleles (R_2_). Within each R count, we then drew the R_2_ count according to its expected share of R in the mixture or blood.

For the main panel, we simulated 600 loci with 300 molecules per locus from each of the mixture and matched blood. We tested tumor fractions of 0, 0.1, 0.2, 0.3, 0.5, 0.7, 1, 1.5, 2, 3, 5, 7, 10, 15, 20, 30 and 50%, up to each biopsy’s estimated purity, which we treated as exact (Results, Section 2.4). For each biopsy at each tested fraction, we generated 157,500 simulated samples. This was five times the number a pilot study estimated we would need to measure rare false-positive rates at the reported precision. We also varied the number of loci and the number of molecules per locus to study how panel size and depth affected the limits (Discussion, Section 3; Supplementary Table S3). To locate each biopsy’s detection and classification limits more precisely, we tested four additional fractions, evenly spaced on a log scale, between the two fractions that bracketed each limit. If an MSS biopsy did not reach a limit at the highest fraction tested, we extended its series to the biopsy’s estimated purity and tested two intermediate fractions as well. At each added fraction, we generated 20,000 simulated samples for that biopsy.

#### Detection tests and limits

A simulated sample passed the count test when we called a shift at three or more loci. At each locus, we compared the mixture with its matched blood using a one-sided Fisher exact test, calling a shift at *p ≤* 0.1*/N* for a panel of *N* loci. This cutoff gives at most 0.1 false shift calls per panel on average when no tumor DNA is present. Under a Poisson model with that mean, three is the smallest count for which the probability of that many or more false calls falls below 0.1%.

After dilution, small R excesses at individual loci can still add up across the panel. For the sum test, we summed the difference in observed R fraction between mixture and matched blood, 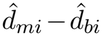, across all sampled loci. As in the Fisher test, under the null hypothesis of equal R fractions, conditioning on the pooled R count at a locus gives a hypergeometric distribution for the R count in the mixture. The resulting variance of the difference in R fractions is 4*p*_*i*_(1 *− p*_*i*_)*/*(2*D −* 1), where *p*_*i*_ is the pooled R fraction and *D* is the number of molecules sampled from each arm. We divided the summed excess by its null standard deviation to obtain

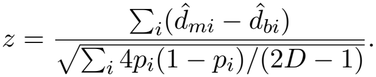

A sample passed the sum test when *z >* 3.09, the one-sided 0.1% cutoff.

We called a sample detected if it passed either the count test or the sum test. The sum test alone targeted a false-positive rate of 0.1%. To measure the false-positive rate of the combined rule, we simulated samples with no tumor DNA. For the main panel of 600 loci and 300 molecules per locus, the count test added few detections beyond those called by the sum test, and the combined false-positive rate was 0.10% across the 87 biopsies. We also measured this rate at each of the 24 combinations of panel size and depth.

We applied the count and sum tests to all 97 undiluted biopsies, using all eligible C loci at their observed sequencing depths in biopsy and matched blood. For the sum test, we used the length-loss-corrected R fractions and calculated the null variance of the summed R excess as ∑_*i*_ *p*_*i*_(1 *− p*_*i*_)(1*/n*_*bi*_ + 1*/n*_*ti*_), where *p*_*i*_ is the pooled R fraction and *n*_*bi*_ and *n*_*ti*_ are the observed molecule counts in blood and biopsy at locus *i*. A biopsy entered the dilution series if it passed either detection test and had at least one locus supporting a purity estimate under the criteria in Section 4.11. These two criteria identified the 87 biopsies used for simulated dilution, 19 MSI-H and 68 MSS.

#### Classification

For classification, we asked how much of the summed R excess came from molecules more than one repeat unit from both germline alleles (R_2_). We expressed this as *Q*, the summed R_2_ excess divided by the summed R excess, whenever the latter was positive. To choose a reference value for *Q*, we compared the lower end of the MSI-H distribution with the upper end of the MSS distribution. At each simulated tumor fraction of 5% or higher, we took the 10th percentile of *Q* among MSI-H samples detected by the sum test and the 90th percentile among MSS samples detected by the same test. Averaged across those tumor fractions, the two percentiles were 0.48 for MSI-H and 0.27 for MSS. Their midpoint, rounded to 0.38, served as the reference.

For each sample detected by the sum test, we compared the summed R_2_ excess, *S*_2_, with 0.38 times the summed R excess, *S*. The classification score *z*_*Q*_ was the difference, *T* = *S*_2_ *−* 0.38 *S*, divided by its null standard deviation. As for the summed R excess, the null variance was

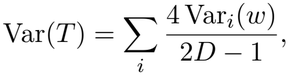

where Var_*i*_(*w*) is the variance of the per-molecule contribution to *T* among the pooled molecules at locus *i*. This contribution is 0 for a germline molecule, *−*0.38 for an R molecule outside R_2_, and 0.62 for an R_2_ molecule. For undiluted biopsies, we used the observed blood and biopsy depths at each locus in the null variance, as for the summed R excess.

We classified a sample as MSI-H when *z*_*Q*_ *>* 3.09 and as MSS when *z*_*Q*_ *< −*3.09 (Supplementary Figure S7). All other detected samples remained unclassified, including those detected only by the count test.

We checked how often a sample received a classification when no tumor DNA was present. Across the 87 biopsies simulated at 600 loci and 300 molecules per locus, no such sample was classified as MSI-H and 0.01% were classified as MSS.

#### Detection and classification limits

For each biopsy and panel setting, we estimated both limits using all samples simulated at each tumor fraction. The detection limit was the lowest tumor fraction at which 90% of those samples passed either detection test. The classification limit was the lowest tumor fraction at which 90% passed the sum test and were correctly classified as MSI-H or MSS. We located each limit by interpolating between tested fractions on a log scale. We also calculated detection limits for the count and sum tests separately. When computing group medians, we treated unreached limits as infinite.

### 4.13 Whole-genome sequencing

We analyzed whole-genome sequencing (WGS) data from 59 biopsies and their matched blood samples. We aligned paired-end reads to GRCh38 (Schneider et al., 2017) with BWA-MEM v0.7.17 (Li, 2013), sorted the alignments by coordinate, and indexed them with SAMtools v1.10 (Danecek et al., 2021). We marked PCR and optical duplicates with GATK MarkDuplicates v4.4.0.0 (McKenna et al., 2010). To call somatic single-nucleotide variants and short insertions and deletions, we ran GATK Mutect2 in paired mode (Benjamin et al., 2019), using each biopsy’s matched blood as the normal sample and gnomAD as the germline resource (Karczewski et al., 2020).

We calculated mutation burden as the number of variants passing Mutect2 filtering per megabase of genome. We annotated the passing variants against GRCh38 with the June 2020 release of ANNOVAR (Wang et al., 2010) and identified *POLE* variants among the annotated exonic calls. Annotation used gene models, dbSNP build 150 (Sherry et al., 2001), the August 2015 release of 1000 Genomes (1000 Genomes Project Consortium, 2015), gnomAD v3.1.2 (Chen et al., 2024), COSMIC v70 (Forbes et al., 2015), dbNSFP v3.5c (Liu et al., 2016), and ESP6500 (Fu et al., 2013). To measure microsatellite instability, we ran MSIsensor2 v0.1 (github.com/niu-lab/msisensor2) on the same alignments and recorded the percentage of sites called unstable among the microsatellites it assessed.

## Supporting information

Supplementary Data 1 Molecule Counts

Supplementary Data 2 Locus Analysis

## Data Availability

Sequencing reads are not yet available. However, all supplementary data and processed results are included. The STORM code is available at https://github.com/levycshl/storm-code.

## Data and code availability

The supplementary data files include molecule counts by repeat length at each locus and the tables underlying the figures and reported results. We will make the sequencing reads available in accordance with participant consent and applicable data-sharing requirements. The STORM code is available at https://github.com/levycshl/storm-code.

## Author contributions

Dan Levy, Michael Wigler, and Zihua Wang designed the study. Zihua Wang and Michael Wigler designed the bench methods. Siran Li helped develop those methods. Dan Levy and Matthew A. Moss developed the computational components. Michael Krasnitz contributed to computational design. Jude Kendall and Zhezhen Yu contributed to software development. Arisa Kapedani, Marina Frimer, and Gary L. Goldberg recruited patients and collected specimens at Northwell Health. Zihua Wang, Joan Alexander, Asya Stepansky, Inessa Hakker, Julie Rosenbaum, and Antoine Gruet performed the laboratory work. Wang established the protocol at the bench, and Alexander oversaw the sample pipeline. Arvind Rishi reviewed the repeat mismatch-repair stains at Northwell Health. Matthew A. Moss, Dan Levy, Michael Wigler, Michael Krasnitz, and Jude Kendall analyzed the data. Dan Levy, Matthew A. Moss, and Michael Wigler wrote the manuscript.

### Acknowledgments

We thank the patients who took part in this study and their families. We thank the research coordinators in Gynecologic Oncology and the Department of Obstetrics and Gynecology at Long Island Jewish Medical Center, Northwell Health, who identified eligible patients, obtained informed consent, labeled the blood and tissue samples, and arranged their transport to CSHL. We used generative AI to assist in preparing the manuscript.

## Supplementary figures

**Figure S1:**
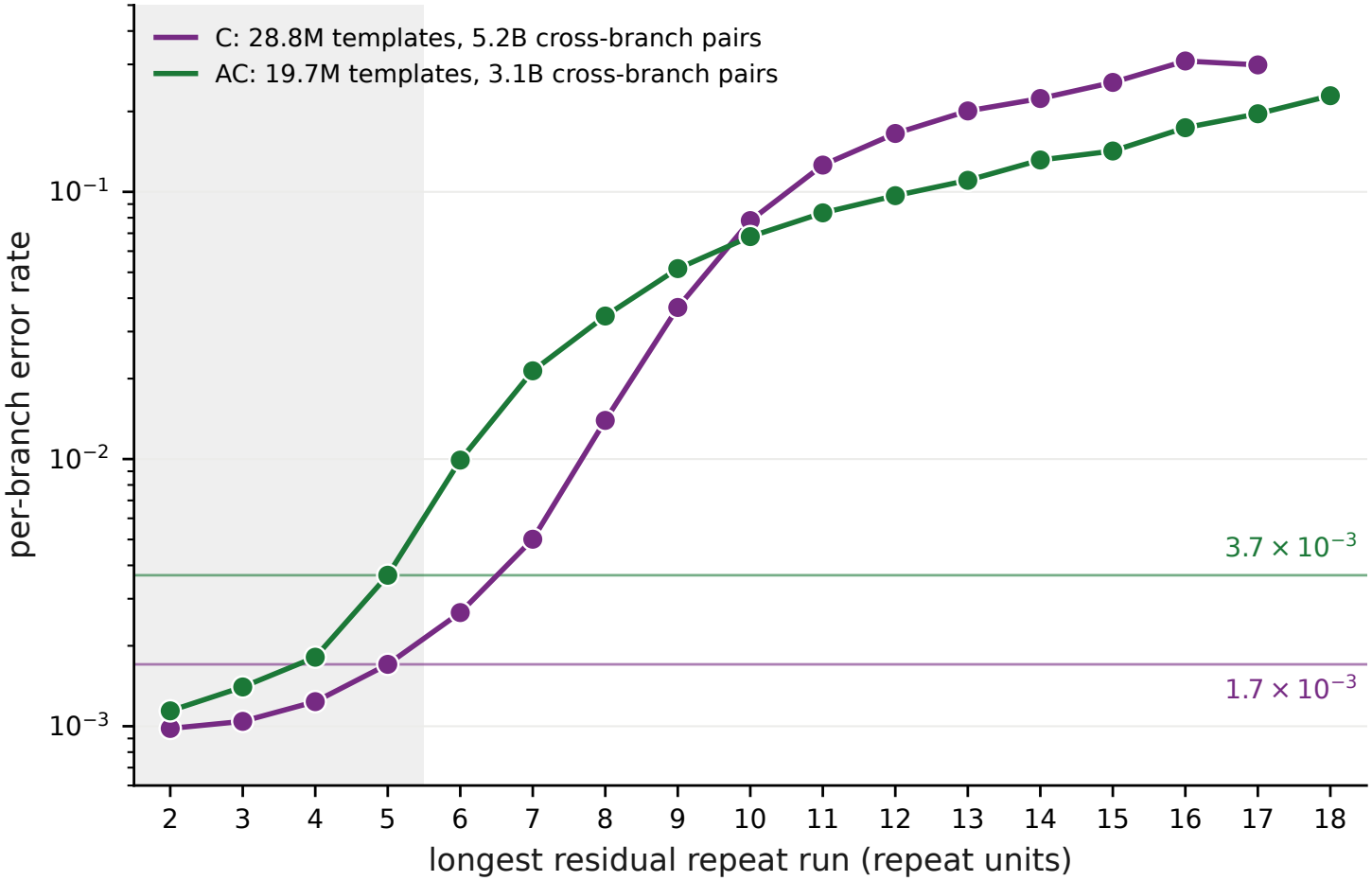
Residual technical error by the longest residual repeat run. Per-branch error rate for C and AC repeat templates against the longest run of the repeat left uninterrupted in the template, estimated from disagreements between length calls from two first-copy branches of the same molecule. Run lengths with fewer than 1,000 cross-branch read pairs are omitted. The shaded region marks the retained range, runs of 5 or fewer units, and the horizontal lines mark the error at 5 units.

**Figure S2:**
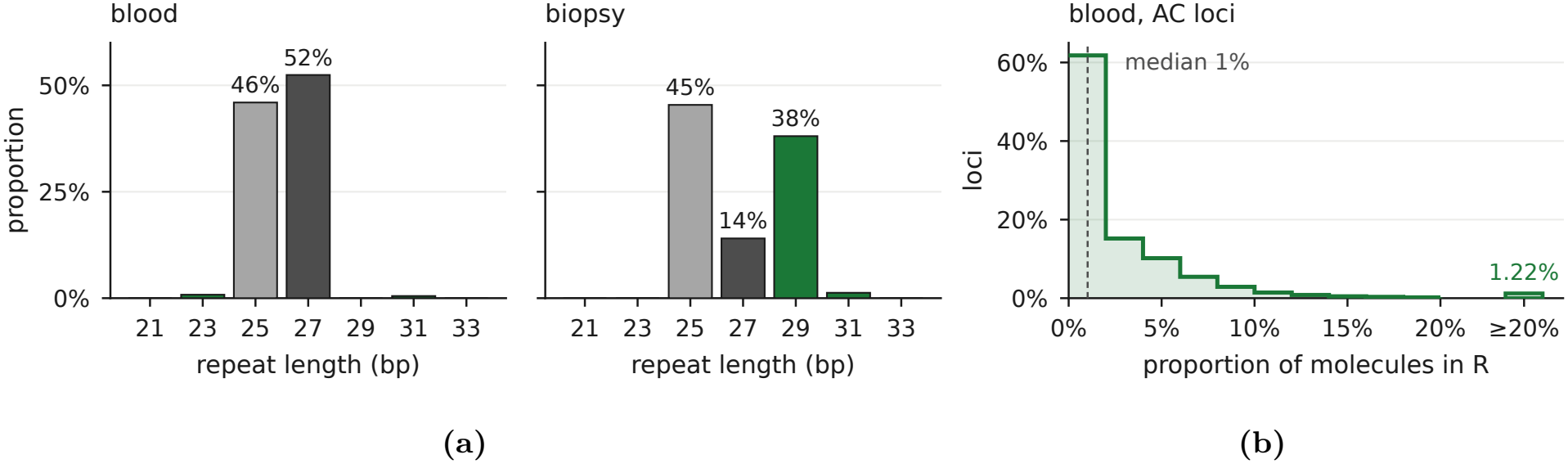
Blood-defined G and R channels at AC repeats. **(a)** Repeat-length proportions at one AC locus in the blood–biopsy pair of Figure 1a. Germline alleles defined by blood: A at 27 bp and B at 25 bp, which together form G; every other length is grouped into R. **(b)** Proportion of molecules in R in blood at AC loci with a confident genotype and sufficient coverage, over all 97 patients. The dashed line marks the median, 1%. The separate bin at the right contains all observations with *R ≥* 20%.

**Figure S3:**
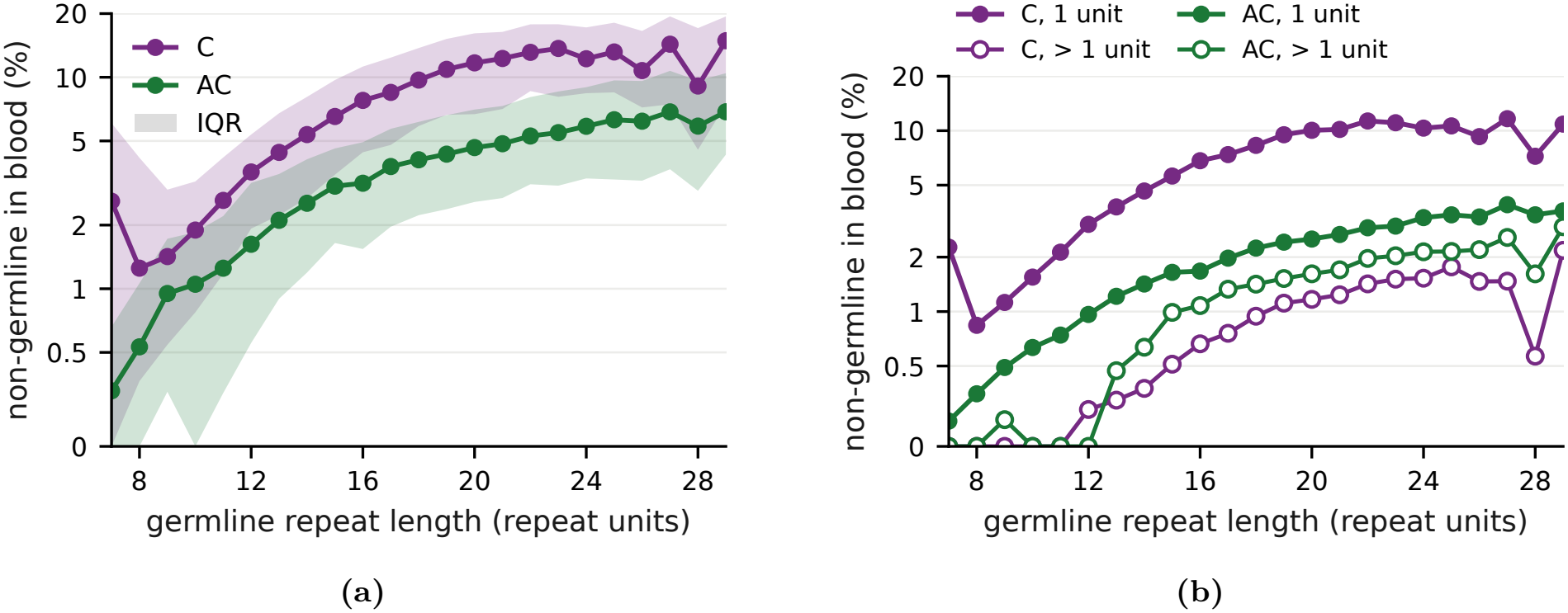
Blood non-germline fraction by germline repeat length. **(a)** Median non-germline fraction in blood per germline allele, binned by the allele’s length in repeat units. Alleles come from eligible C and AC loci over all 97 patients; bands are interquartile ranges across alleles. Each non-germline molecule is attributed to the nearer germline allele. **(b)** Non-germline fraction binned by distance from the germline allele length: one repeat unit (filled) and more than one (open). Bins with fewer than 50 alleles are not shown. The vertical axis is linear below 0.5% and logarithmic above.

**Figure S4:**
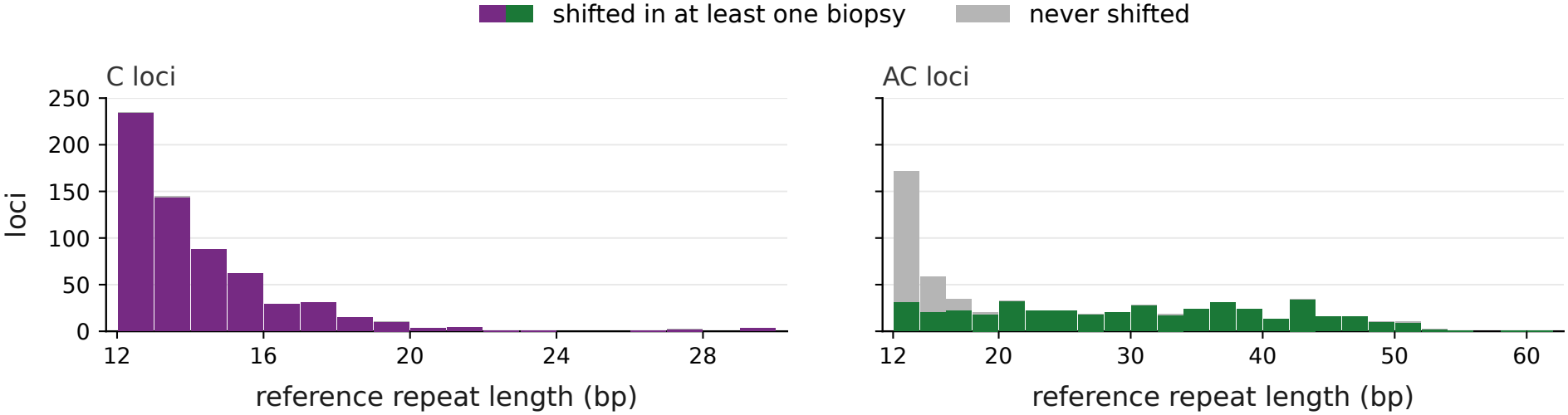
Reference lengths of retained and excluded loci. Histograms of reference length for the 630 C loci (left, 1-bp bins) and 630 AC loci (right, 2-bp bins). Gray marks loci with no detected shift in any of the 97 biopsies, which are excluded from the informative loci used from Figure 2b onward; the other loci have at least one detected shift.

**Figure S5:**
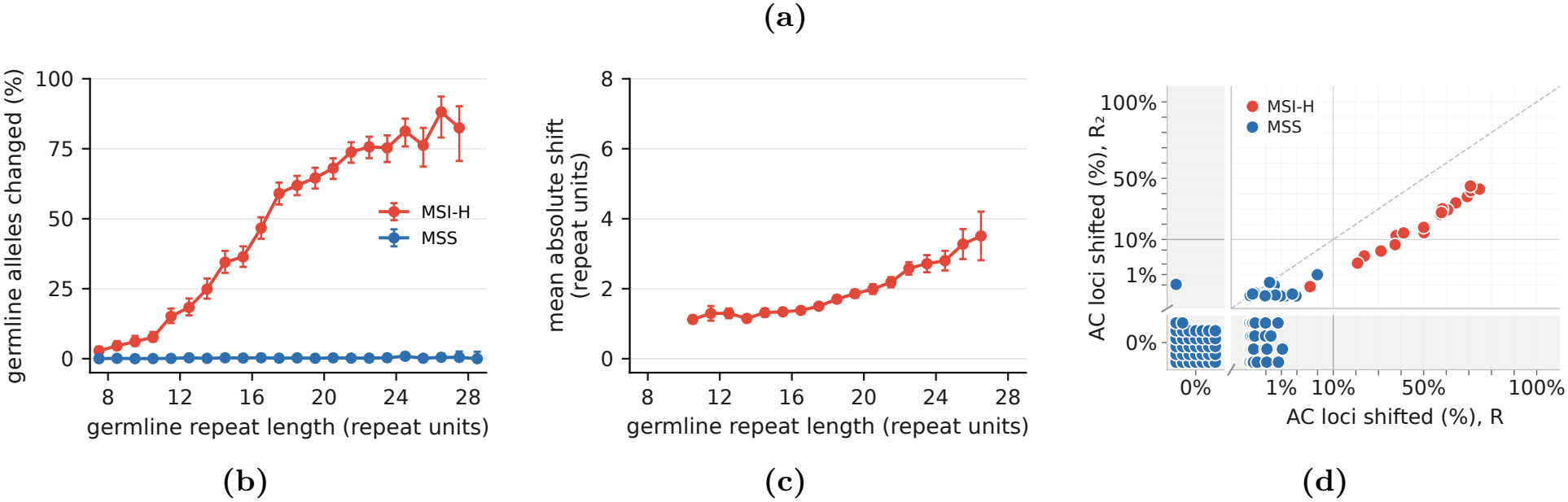
Germline allele changes at AC loci. **(a)** Loci by the number of changed germline alleles, and changed alleles by shift direction and size in repeat units, by group. Cells give the median across biopsies with the interquartile range beneath. The changed-allele columns include biopsies with at least 50 changed AC alleles. No MSS biopsy reached this threshold, so the italic percentages pool all 99 changed AC alleles (*). **(b)** Proportion of AC germline alleles with an inferred change, binned by germline repeat length in repeat units. **(c)** Mean absolute shift of changed AC alleles binned by germline repeat length; MSS is omitted because no length bin reached 50 changed alleles. Bars show 95% Wilson intervals for the proportion of alleles changed in (b) and ±1.96 standard errors around the mean absolute shift in (c). Bins with fewer than 50 alleles in (b), or 50 changed alleles in (c), are not shown. **(d)** Each biopsy’s AC-shift proportion under *R*_2_ against its proportion under *R*. Axes are logarithmic below 10% and linear above. Shaded strips hold biopsies with zero proportions under the corresponding criterion.

**Figure S6:**
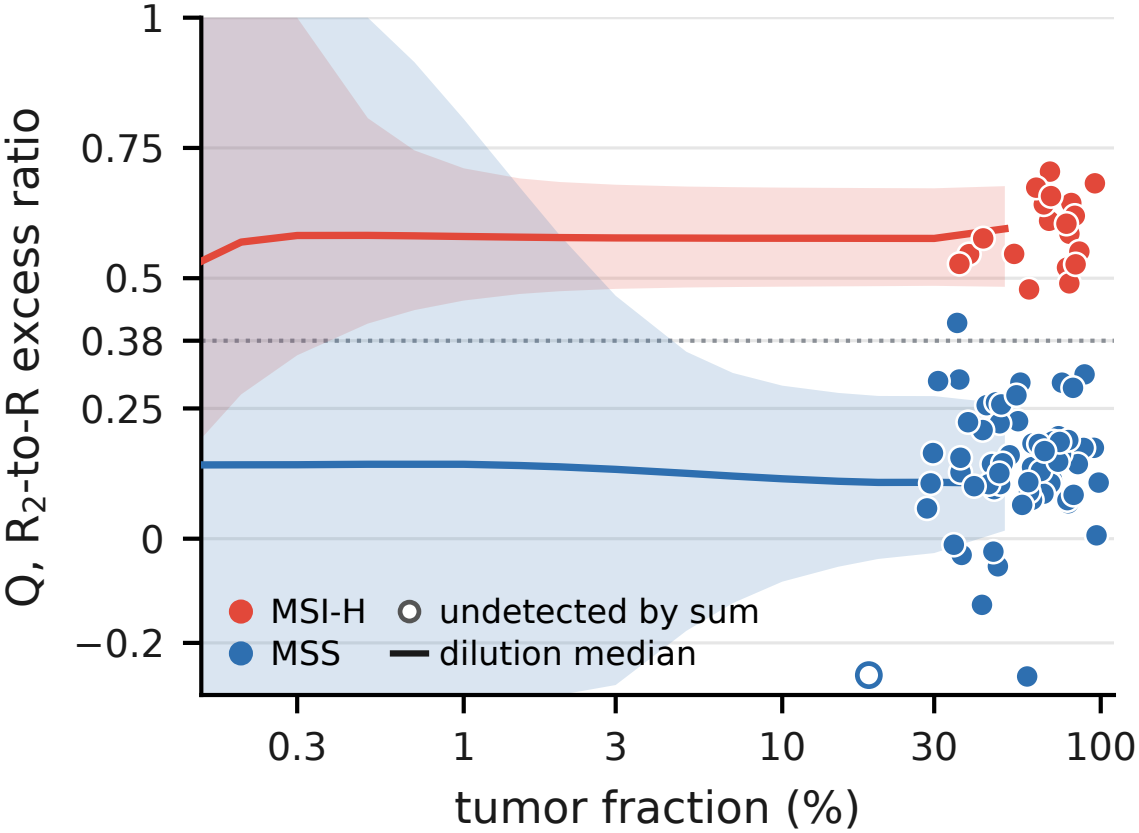
Contribution of shifts of two or more units to the summed excess under dilution. *Q* is the summed *R*_2_ excess divided by the summed *R* excess. Points show the undiluted biopsies at their estimated tumor fractions. Open points indicate biopsies undetected by the sum test. Lines and bands show the median and the 10th to 90th percentiles of *Q* among simulated samples with a defined *Q*, pooled by group. At low tumor fractions the bands extend beyond the plotted range. The dotted line marks the classification reference, *Q* = 0.38.

**Figure S7:**
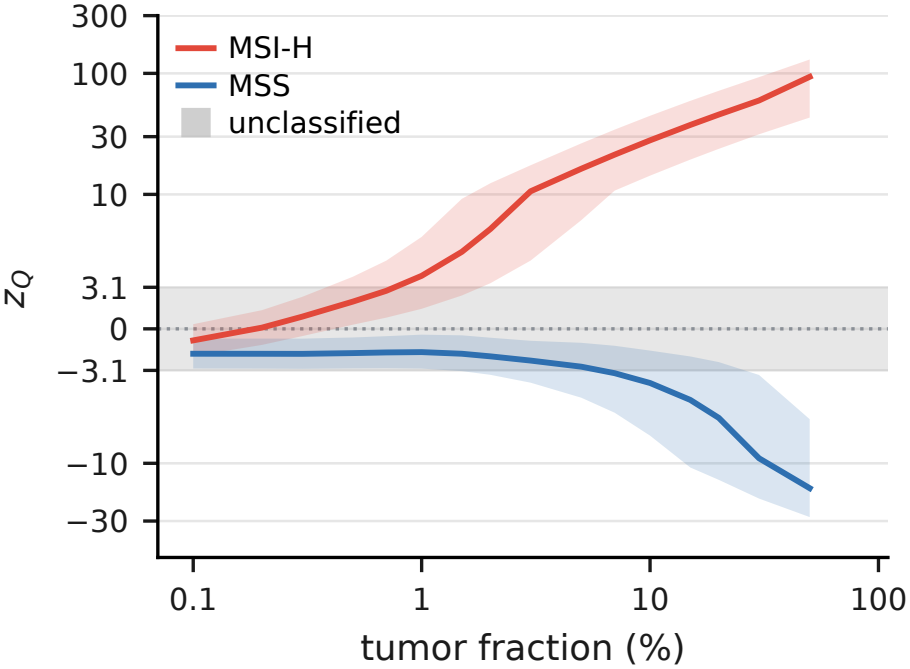
Q’s distance from the reference under simulated dilution. *z*_*Q*_ is the distance of Q from the reference value of 0.38, in units of its standard error. It is plotted against tumor fraction for simulated samples from all biopsies with tumor-fraction estimates, including only samples detected by the sum test at 600 loci with 300 molecules per locus. Lines and bands show the median and the 10th to 90th percentiles, pooled by group. Detected samples are classified MSI-H above 3.09 and MSS below *−*3.09; between the two they are detected but unclassified.

## Supplementary tables

**Table S1:** Clinical and pathological characteristics of the cohort. Number of biopsies in the whole cohort, by tissue type and by group. Benign includes mucinous cystadenoma. The group is MSI-H or MSS, assigned from the C-shift proportion (Figure 2b); the two biopsies with a pathogenic *POLE* variant are MSS. Mismatch-repair status by immunohistochemistry (IHC) is the classification after pathology re-review of four biopsies: two initially pMMR were reclassified dMMR with MLH1 and PMS2 loss, one pMMR and one dMMR were confirmed. ND, not determined. Pathology codes in parentheses are used in Supplementary Table S2.

|  | All<br>(n = 97) | Endometrial<br>(n = 79) | Ovarian<br>(n = 18) | MSI-H<br>(n = 19) | MSS<br>(n = 78) |
|---|---|---|---|---|---|
| *Tissue type* |  |  |  |  |  |
| Endometrial | 79 | 79 | 0 | 19 | 60 |
| Ovarian | 18 | 0 | 18 | 0 | 18 |
| *Group* |  |  |  |  |  |
| MSI-H | 19 | 19 | 0 | 19 | 0 |
| MSS | 78 | 60 | 18 | 0 | 78 |
| *Pathology* |  |  |  |  |  |
| Endometrioid adenocarcinoma (EAC) | 36 | 35 | 1 | 18 | 18 |
| Serous carcinoma (SC) | 31 | 21 | 10 | 0 | 31 |
| Clear cell carcinoma (CCC) | 7 | 7 | 0 | 0 | 7 |
| Benign | 6 | 2 | 4 | 0 | 6 |
| Carcinosarcoma (CS) | 4 | 4 | 0 | 0 | 4 |
| Adenosarcoma (AS) | 3 | 3 | 0 | 0 | 3 |
| Dedifferentiated endometrial carcinoma (DDEC) | 2 | 2 | 0 | 1 | 1 |
| Mixed serous and endometrioid carcinoma (MSEC) | 2 | 2 | 0 | 0 | 2 |
| High-grade endometrial carcinoma (HGEC) | 1 | 1 | 0 | 0 | 1 |
| High-grade endometrial carcinoma with clear cell features (HGEC-CC) | 1 | 1 | 0 | 0 | 1 |
| Low-grade endometrial stromal sarcoma (LGESS) | 1 | 1 | 0 | 0 | 1 |
| Metastatic high-grade serous carcinoma (mHGSC) | 1 | 0 | 1 | 0 | 1 |
| Mucinous carcinoma (MC) | 1 | 0 | 1 | 0 | 1 |
| Other | 1 | 0 | 1 | 0 | 1 |
| *FIGO stage* |  |  |  |  |  |
| I | 43 | 43 | 0 | 13 | 30 |
| II | 4 | 3 | 1 | 0 | 4 |
| III | 19 | 13 | 6 | 2 | 17 |
| IV | 8 | 6 | 2 | 1 | 7 |
| ND | 23 | 14 | 9 | 3 | 20 |
| *Mismatch-repair status by IHC, after re-review* |  |  |  |  |  |
| dMMR | 20 | 20 | 0 | 19 | 1 |
| pMMR | 48 | 46 | 2 | 0 | 48 |
| ND | 29 | 13 | 16 | 0 | 29 |
| *Enzyme loss on IHC* |  |  |  |  |  |
| MLH1 and PMS2 | 17 | 17 | 0 | 16 | 1 |
| MSH2 | 1 | 1 | 0 | 1 | 0 |
| MSH6 | 2 | 2 | 0 | 2 | 0 |
| None | 48 | 46 | 2 | 0 | 48 |
| ND | 29 | 13 | 16 | 0 | 29 |
| *Pathology re-review* |  |  |  |  |  |
| Re-reviewed | 4 | 4 | 0 | 2 | 2 |
| *Pathogenic* POLE *variant* |  |  |  |  |  |
| Present | 2 | 2 | 0 | 0 | 2 |

**Table S2:**
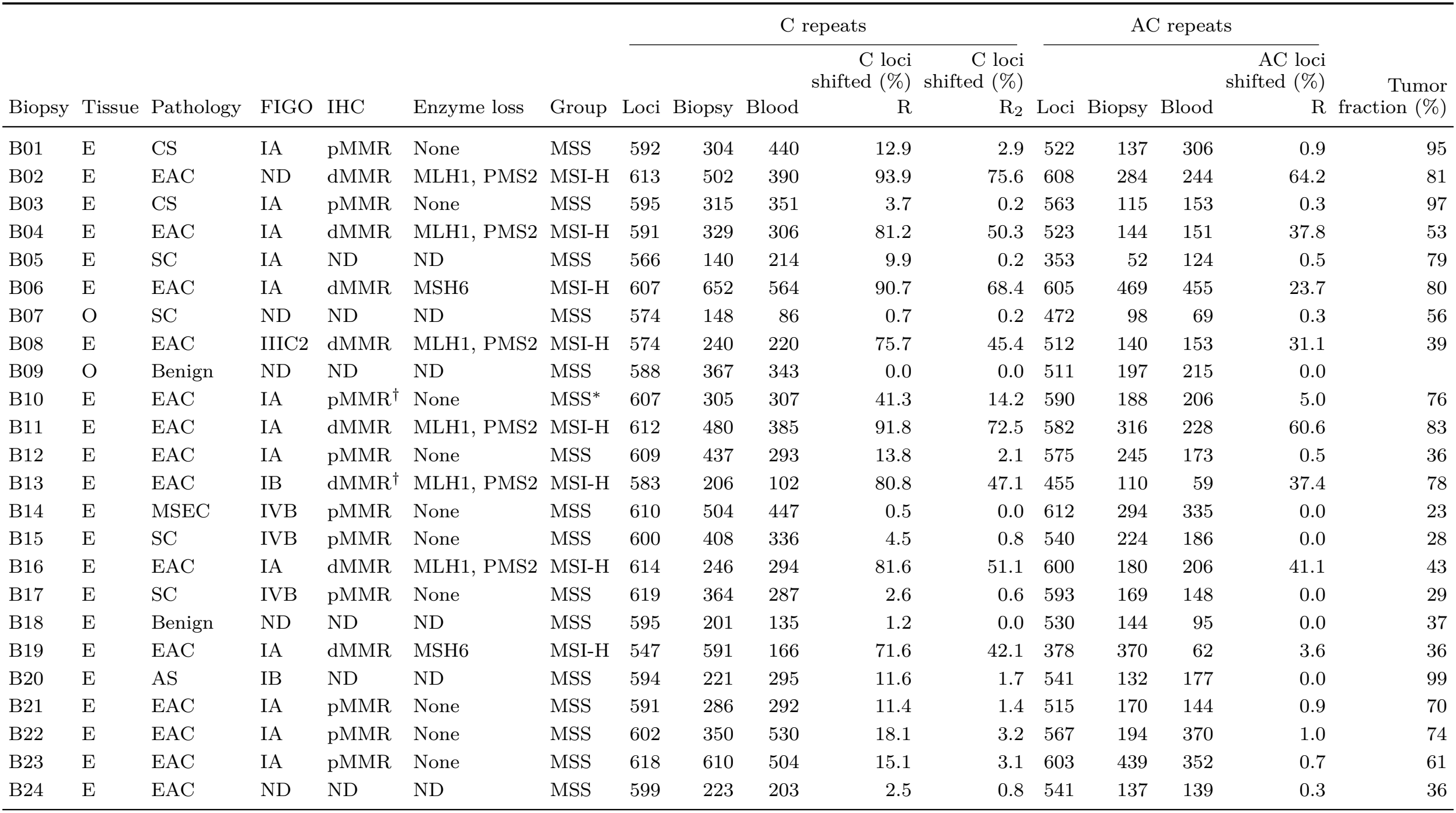
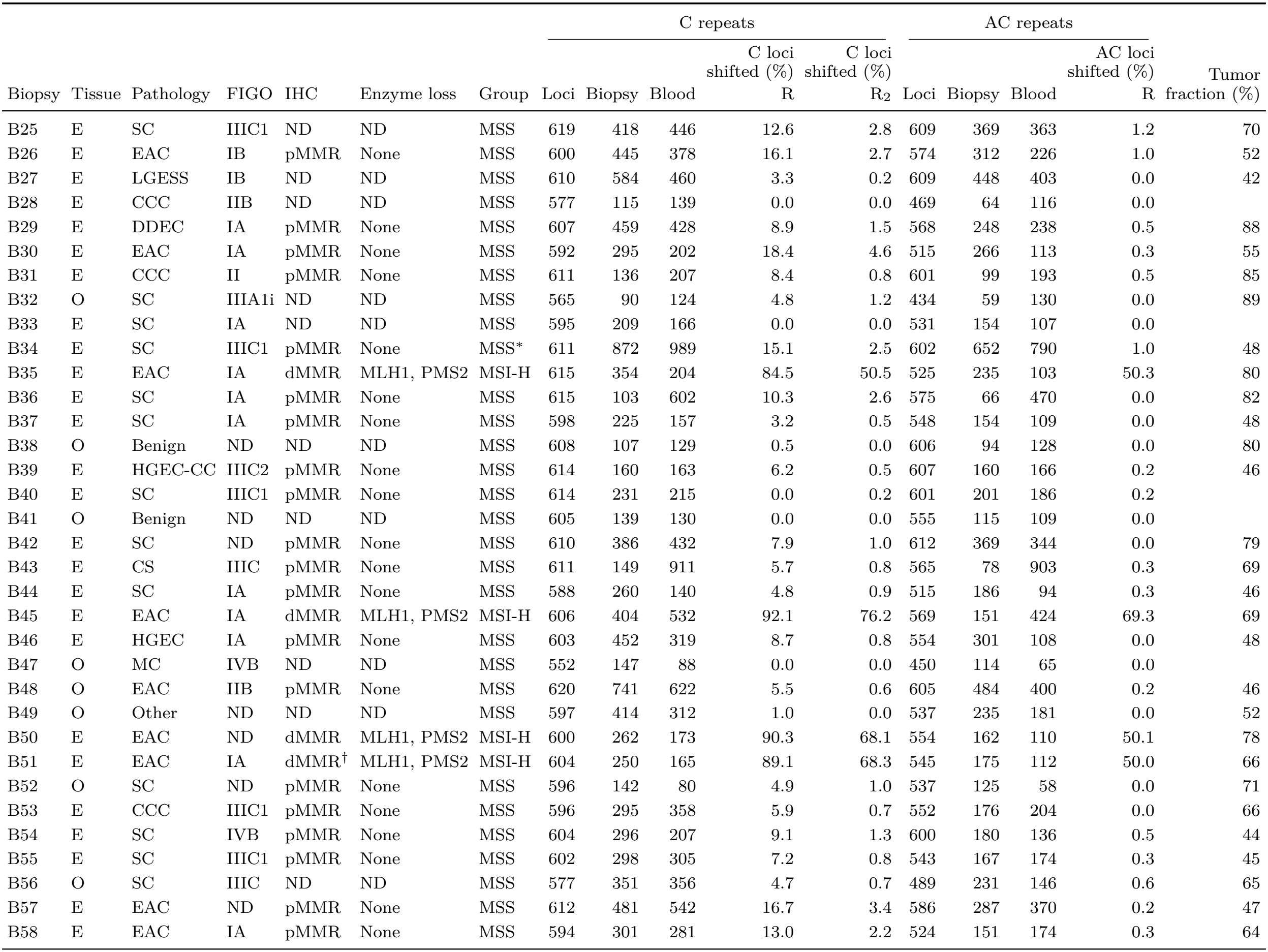
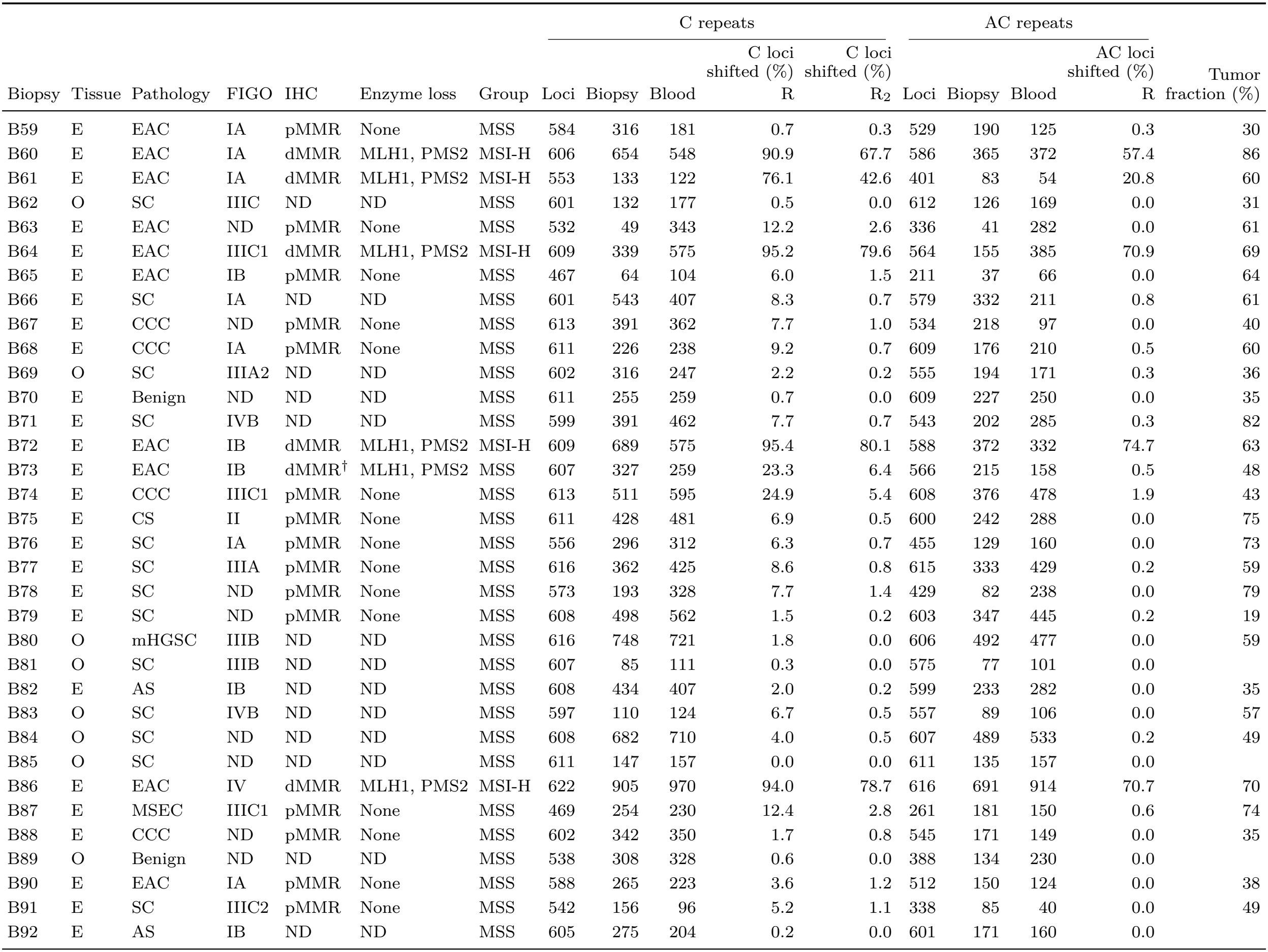
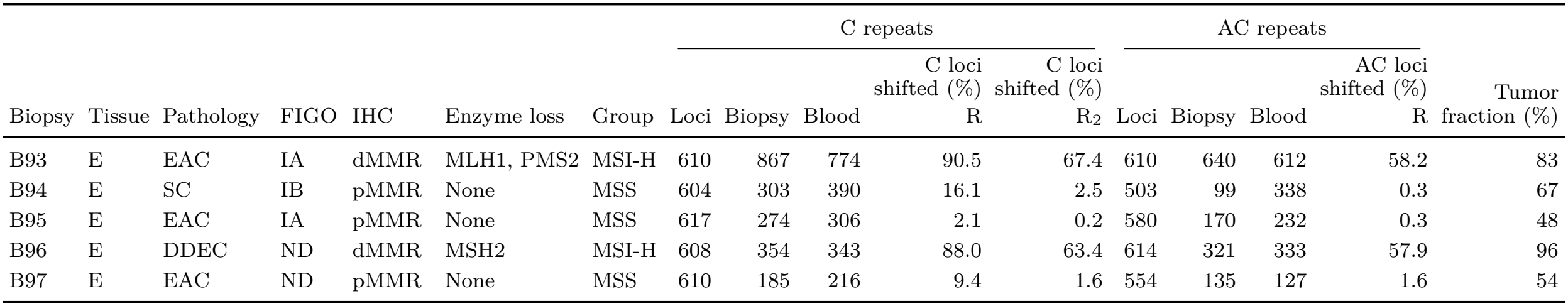
Clinical details and repeat measurements for each patient. One row per biopsy, coded B01 to B97. Tissue: E, endometrial; O, ovarian. Pathology: EAC, endometrioid adenocarcinoma; SC, serous carcinoma; CCC, clear cell carcinoma; CS, carcinosarcoma; AS, adenosarcoma; MSEC, mixed serous and endometrioid carcinoma; DDEC, dedifferentiated endometrial carcinoma; LGESS, low-grade endometrial stromal sarcoma; HGEC-CC, high-grade endometrial carcinoma with clear cell features; HGEC, high-grade endometrial carcinoma; MC, mucinous carcinoma; mHGSC, metastatic high-grade serous carcinoma. Benign includes mucinous cystadenoma. FIGO, FIGO stage as recorded; ND, not determined. IHC, mismatch-repair status by immunohistochemistry after pathology re-review; *†* marks the four re-reviewed biopsies (two reclassified from pMMR to dMMR with MLH1 and PMS2 loss, one pMMR and one dMMR confirmed). Enzyme loss, mismatch-repair enzymes lost on IHC. Group, MSI-H or MSS from the C-shift proportion (Figure 2b); * marks the two biopsies with a pathogenic *POLE* variant. The Loci columns count all eligible loci. The C-shift proportion for R and R_2_ and the AC-shift proportion for R use only loci that were both eligible in that biopsy and informative in the cohort. The Biopsy and Blood columns give median molecules per eligible locus in each sample. Tumor fraction, the estimate of Results, Section 2.4, in percent, blank where no estimate was available.

|  |  |  |  |  |  |  | C repeats |  |  |  |  | AC repeats |  |  |  |  |
| Biopsy | Tissue | Pathology | FIGO | IHC | Enzyme loss | Group | Loci | Biopsy | Blood | C loci shifted (%) R | C loci shifted (%) R<sub>2</sub> | Loci | Biopsy | Blood | AC loci shifted (%) R | Tumor fraction (%) |
|---|---|---|---|---|---|---|---|---|---|---|---|---|---|---|---|---|
| B01 | E | CS | IA | pMMR | None | MSS | 592 | 304 | 440 | 12.9 | 2.9 | 522 | 137 | 306 | 0.9 | 95 |
| B02 | E | EAC | ND | dMMR | MLH1, PMS2 | MSI-H | 613 | 502 | 390 | 93.9 | 75.6 | 608 | 284 | 244 | 64.2 | 81 |
| B03 | E | CS | IA | pMMR | None | MSS | 595 | 315 | 351 | 3.7 | 0.2 | 563 | 115 | 153 | 0.3 | 97 |
| B04 | E | EAC | IA | dMMR | MLH1, PMS2 | MSI-H | 591 | 329 | 306 | 81.2 | 50.3 | 523 | 144 | 151 | 37.8 | 53 |
| B05 | E | SC | IA | ND | ND | MSS | 566 | 140 | 214 | 9.9 | 0.2 | 353 | 52 | 124 | 0.5 | 79 |
| B06 | E | EAC | IA | dMMR | MSH6 | MSI-H | 607 | 652 | 564 | 90.7 | 68.4 | 605 | 469 | 455 | 23.7 | 80 |
| B07 | O | SC | ND | ND | ND | MSS | 574 | 148 | 86 | 0.7 | 0.2 | 472 | 98 | 69 | 0.3 | 56 |
| B08 | E | EAC | IIIC2 | dMMR | MLH1, PMS2 | MSI-H | 574 | 240 | 220 | 75.7 | 45.4 | 512 | 140 | 153 | 31.1 | 39 |
| B09 | O | Benign | ND | ND | ND | MSS | 588 | 367 | 343 | 0.0 | 0.0 | 511 | 197 | 215 | 0.0 |  |
| B10 | E | EAC | IA | pMMR<sup>†</sup> | None | MSS<sup>*</sup> | 607 | 305 | 307 | 41.3 | 14.2 | 590 | 188 | 206 | 5.0 | 76 |
| B11 | E | EAC | IA | dMMR | MLH1, PMS2 | MSI-H | 612 | 480 | 385 | 91.8 | 72.5 | 582 | 316 | 228 | 60.6 | 83 |
| B12 | E | EAC | IA | pMMR | None | MSS | 609 | 437 | 293 | 13.8 | 2.1 | 575 | 245 | 173 | 0.5 | 36 |
| B13 | E | EAC | IB | dMMR<sup>†</sup> | MLH1, PMS2 | MSI-H | 583 | 206 | 102 | 80.8 | 47.1 | 455 | 110 | 59 | 37.4 | 78 |
| B14 | E | MSEC | IVB | pMMR | None | MSS | 610 | 504 | 447 | 0.5 | 0.0 | 612 | 294 | 335 | 0.0 | 23 |
| B15 | E | SC | IVB | pMMR | None | MSS | 600 | 408 | 336 | 4.5 | 0.8 | 540 | 224 | 186 | 0.0 | 28 |
| B16 | E | EAC | IA | dMMR | MLH1, PMS2 | MSI-H | 614 | 246 | 294 | 81.6 | 51.1 | 600 | 180 | 206 | 41.1 | 43 |
| B17 | E | SC | IVB | pMMR | None | MSS | 619 | 364 | 287 | 2.6 | 0.6 | 593 | 169 | 148 | 0.0 | 29 |
| B18 | E | Benign | ND | ND | ND | MSS | 595 | 201 | 135 | 1.2 | 0.0 | 530 | 144 | 95 | 0.0 | 37 |
| B19 | E | EAC | IA | dMMR | MSH6 | MSI-H | 547 | 591 | 166 | 71.6 | 42.1 | 378 | 370 | 62 | 3.6 | 36 |
| B20 | E | AS | IB | ND | ND | MSS | 594 | 221 | 295 | 11.6 | 1.7 | 541 | 132 | 177 | 0.0 | 99 |
| B21 | E | EAC | IA | pMMR | None | MSS | 591 | 286 | 292 | 11.4 | 1.4 | 515 | 170 | 144 | 0.9 | 70 |
| B22 | E | EAC | IA | pMMR | None | MSS | 602 | 350 | 530 | 18.1 | 3.2 | 567 | 194 | 370 | 1.0 | 74 |
| B23 | E | EAC | IA | pMMR | None | MSS | 618 | 610 | 504 | 15.1 | 3.1 | 603 | 439 | 352 | 0.7 | 61 |
| B24 | E | EAC | ND | ND | ND | MSS | 599 | 223 | 203 | 2.5 | 0.8 | 541 | 137 | 139 | 0.3 | 36 |
|  |  |  |  |  |  |  | C repeats |  |  |  |  | AC repeats |  |  |  |  |
| Biopsy | Tissue | Pathology | FIGO | IHC | Enzyme loss | Group | Loci | Biopsy | Blood | C loci shifted (%) R | C loci shifted (%) R<sub>2</sub> | Loci | Biopsy | Blood | AC loci shifted (%) R | Tumor fraction (%) |
| B25 | E | SC | IIIC1 | ND | ND | MSS | 619 | 418 | 446 | 12.6 | 2.8 | 609 | 369 | 363 | 1.2 | 70 |
| B26 | E | EAC | IB | pMMR | None | MSS | 600 | 445 | 378 | 16.1 | 2.7 | 574 | 312 | 226 | 1.0 | 52 |
| B27 | E | LGESS | IB | ND | ND | MSS | 610 | 584 | 460 | 3.3 | 0.2 | 609 | 448 | 403 | 0.0 | 42 |
| B28 | E | CCC | IIB | ND | ND | MSS | 577 | 115 | 139 | 0.0 | 0.0 | 469 | 64 | 116 | 0.0 |  |
| B29 | E | DDEC | IA | pMMR | None | MSS | 607 | 459 | 428 | 8.9 | 1.5 | 568 | 248 | 238 | 0.5 | 88 |
| B30 | E | EAC | IA | pMMR | None | MSS | 592 | 295 | 202 | 18.4 | 4.6 | 515 | 266 | 113 | 0.3 | 55 |
| B31 | E | CCC | II | pMMR | None | MSS | 611 | 136 | 207 | 8.4 | 0.8 | 601 | 99 | 193 | 0.5 | 85 |
| B32 | O | SC | IIIA1i | ND | ND | MSS | 565 | 90 | 124 | 4.8 | 1.2 | 434 | 59 | 130 | 0.0 | 89 |
| B33 | E | SC | IA | ND | ND | MSS | 595 | 209 | 166 | 0.0 | 0.0 | 531 | 154 | 107 | 0.0 |  |
| B34 | E | SC | IIIC1 | pMMR | None | MSS<sup>*</sup> | 611 | 872 | 989 | 15.1 | 2.5 | 602 | 652 | 790 | 1.0 | 48 |
| B35 | E | EAC | IA | dMMR | MLH1, PMS2 | MSI-H | 615 | 354 | 204 | 84.5 | 50.5 | 525 | 235 | 103 | 50.3 | 80 |
| B36 | E | SC | IA | pMMR | None | MSS | 615 | 103 | 602 | 10.3 | 2.6 | 575 | 66 | 470 | 0.0 | 82 |
| B37 | E | SC | IA | pMMR | None | MSS | 598 | 225 | 157 | 3.2 | 0.5 | 548 | 154 | 109 | 0.0 | 48 |
| B38 | O | Benign | ND | ND | ND | MSS | 608 | 107 | 129 | 0.5 | 0.0 | 606 | 94 | 128 | 0.0 | 80 |
| B39 | E | HGEC-CC | IIIC2 | pMMR | None | MSS | 614 | 160 | 163 | 6.2 | 0.5 | 607 | 160 | 166 | 0.2 | 46 |
| B40 | E | SC | IIIC1 | pMMR | None | MSS | 614 | 231 | 215 | 0.0 | 0.2 | 601 | 201 | 186 | 0.2 |  |
| B41 | O | Benign | ND | ND | ND | MSS | 605 | 139 | 130 | 0.0 | 0.0 | 555 | 115 | 109 | 0.0 |  |
| B42 | E | SC | ND | pMMR | None | MSS | 610 | 386 | 432 | 7.9 | 1.0 | 612 | 369 | 344 | 0.0 | 79 |
| B43 | E | CS | IIIC | pMMR | None | MSS | 611 | 149 | 911 | 5.7 | 0.8 | 565 | 78 | 903 | 0.3 | 69 |
| B44 | E | SC | IA | pMMR | None | MSS | 588 | 260 | 140 | 4.8 | 0.9 | 515 | 186 | 94 | 0.3 | 46 |
| B45 | E | EAC | IA | dMMR | MLH1, PMS2 | MSI-H | 606 | 404 | 532 | 92.1 | 76.2 | 569 | 151 | 424 | 69.3 | 69 |
| B46 | E | HGEC | IA | pMMR | None | MSS | 603 | 452 | 319 | 8.7 | 0.8 | 554 | 301 | 108 | 0.0 | 48 |
| B47 | O | MC | IVB | ND | ND | MSS | 552 | 147 | 88 | 0.0 | 0.0 | 450 | 114 | 65 | 0.0 |  |
| B48 | O | EAC | IIB | pMMR | None | MSS | 620 | 741 | 622 | 5.5 | 0.6 | 605 | 484 | 400 | 0.2 | 46 |
| B49 | O | Other | ND | ND | ND | MSS | 597 | 414 | 312 | 1.0 | 0.0 | 537 | 235 | 181 | 0.0 | 52 |
| B50 | E | EAC | ND | dMMR | MLH1, PMS2 | MSI-H | 600 | 262 | 173 | 90.3 | 68.1 | 554 | 162 | 110 | 50.1 | 78 |
| B51 | E | EAC | IA | dMMR<sup>†</sup> | MLH1, PMS2 | MSI-H | 604 | 250 | 165 | 89.1 | 68.3 | 545 | 175 | 112 | 50.0 | 66 |
| B52 | O | SC | ND | pMMR | None | MSS | 596 | 142 | 80 | 4.9 | 1.0 | 537 | 125 | 58 | 0.0 | 71 |
| B53 | E | CCC | IIIC1 | pMMR | None | MSS | 596 | 295 | 358 | 5.9 | 0.7 | 552 | 176 | 204 | 0.0 | 66 |
| B54 | E | SC | IVB | pMMR | None | MSS | 604 | 296 | 207 | 9.1 | 1.3 | 600 | 180 | 136 | 0.5 | 44 |
| B55 | E | SC | IIIC1 | pMMR | None | MSS | 602 | 298 | 305 | 7.2 | 0.8 | 543 | 167 | 174 | 0.3 | 45 |
| B56 | O | SC | IIIC | ND | ND | MSS | 577 | 351 | 356 | 4.7 | 0.7 | 489 | 231 | 146 | 0.6 | 65 |
| B57 | E | EAC | ND | pMMR | None | MSS | 612 | 481 | 542 | 16.7 | 3.4 | 586 | 287 | 370 | 0.2 | 47 |
| B58 | E | EAC | IA | pMMR | None | MSS | 594 | 301 | 281 | 13.0 | 2.2 | 524 | 151 | 174 | 0.3 | 64 |
|  |  |  |  |  |  |  | C repeats |  |  |  |  | AC repeats |  |  |  |  |
| Biopsy | Tissue | Pathology | FIGO | IHC | Enzyme loss | Group | Loci | Biopsy | Blood | C loci shifted (%) R | C loci shifted (%) R<sub>2</sub> | Loci | Biopsy | Blood | AC loci shifted (%) R | Tumor fraction (%) |
| B59 | E | EAC | IA | pMMR | None | MSS | 584 | 316 | 181 | 0.7 | 0.3 | 529 | 190 | 125 | 0.3 | 30 |
| B60 | E | EAC | IA | dMMR | MLH1, PMS2 | MSI-H | 606 | 654 | 548 | 90.9 | 67.7 | 586 | 365 | 372 | 57.4 | 86 |
| B61 | E | EAC | IA | dMMR | MLH1, PMS2 | MSI-H | 553 | 133 | 122 | 76.1 | 42.6 | 401 | 83 | 54 | 20.8 | 60 |
| B62 | O | SC | IIIC | ND | ND | MSS | 601 | 132 | 177 | 0.5 | 0.0 | 612 | 126 | 169 | 0.0 | 31 |
| B63 | E | EAC | ND | pMMR | None | MSS | 532 | 49 | 343 | 12.2 | 2.6 | 336 | 41 | 282 | 0.0 | 61 |
| B64 | E | EAC | IIIC1 | dMMR | MLH1, PMS2 | MSI-H | 609 | 339 | 575 | 95.2 | 79.6 | 564 | 155 | 385 | 70.9 | 69 |
| B65 | E | EAC | IB | pMMR | None | MSS | 467 | 64 | 104 | 6.0 | 1.5 | 211 | 37 | 66 | 0.0 | 64 |
| B66 | E | SC | IA | ND | ND | MSS | 601 | 543 | 407 | 8.3 | 0.7 | 579 | 332 | 211 | 0.8 | 61 |
| B67 | E | CCC | ND | pMMR | None | MSS | 613 | 391 | 362 | 7.7 | 1.0 | 534 | 218 | 97 | 0.0 | 40 |
| B68 | E | CCC | IA | pMMR | None | MSS | 611 | 226 | 238 | 9.2 | 0.7 | 609 | 176 | 210 | 0.5 | 60 |
| B69 | O | SC | IIIA2 | ND | ND | MSS | 602 | 316 | 247 | 2.2 | 0.2 | 555 | 194 | 171 | 0.3 | 36 |
| B70 | E | Benign | ND | ND | ND | MSS | 611 | 255 | 259 | 0.7 | 0.0 | 609 | 227 | 250 | 0.0 | 35 |
| B71 | E | SC | IVB | ND | ND | MSS | 599 | 391 | 462 | 7.7 | 0.7 | 543 | 202 | 285 | 0.3 | 82 |
| B72 | E | EAC | IB | dMMR | MLH1, PMS2 | MSI-H | 609 | 689 | 575 | 95.4 | 80.1 | 588 | 372 | 332 | 74.7 | 63 |
| B73 | E | EAC | IB | dMMR<sup>†</sup> | MLH1, PMS2 | MSS | 607 | 327 | 259 | 23.3 | 6.4 | 566 | 215 | 158 | 0.5 | 48 |
| B74 | E | CCC | IIIC1 | pMMR | None | MSS | 613 | 511 | 595 | 24.9 | 5.4 | 608 | 376 | 478 | 1.9 | 43 |
| B75 | E | CS | II | pMMR | None | MSS | 611 | 428 | 481 | 6.9 | 0.5 | 600 | 242 | 288 | 0.0 | 75 |
| B76 | E | SC | IA | pMMR | None | MSS | 556 | 296 | 312 | 6.3 | 0.7 | 455 | 129 | 160 | 0.0 | 73 |
| B77 | E | SC | IIIA | pMMR | None | MSS | 616 | 362 | 425 | 8.6 | 0.8 | 615 | 333 | 429 | 0.2 | 59 |
| B78 | E | SC | ND | pMMR | None | MSS | 573 | 193 | 328 | 7.7 | 1.4 | 429 | 82 | 238 | 0.0 | 79 |
| B79 | E | SC | ND | pMMR | None | MSS | 608 | 498 | 562 | 1.5 | 0.2 | 603 | 347 | 445 | 0.2 | 19 |
| B80 | O | mHGSC | IIIB | ND | ND | MSS | 616 | 748 | 721 | 1.8 | 0.0 | 606 | 492 | 477 | 0.0 | 59 |
| B81 | O | SC | IIIB | ND | ND | MSS | 607 | 85 | 111 | 0.3 | 0.0 | 575 | 77 | 101 | 0.0 |  |
| B82 | E | AS | IB | ND | ND | MSS | 608 | 434 | 407 | 2.0 | 0.2 | 599 | 233 | 282 | 0.0 | 35 |
| B83 | O | SC | IVB | ND | ND | MSS | 597 | 110 | 124 | 6.7 | 0.5 | 557 | 89 | 106 | 0.0 | 57 |
| B84 | O | SC | ND | ND | ND | MSS | 608 | 682 | 710 | 4.0 | 0.5 | 607 | 489 | 533 | 0.2 | 49 |
| B85 | O | SC | ND | ND | ND | MSS | 611 | 147 | 157 | 0.0 | 0.0 | 611 | 135 | 157 | 0.0 |  |
| B86 | E | EAC | IV | dMMR | MLH1, PMS2 | MSI-H | 622 | 905 | 970 | 94.0 | 78.7 | 616 | 691 | 914 | 70.7 | 70 |
| B87 | E | MSEC | IIIC1 | pMMR | None | MSS | 469 | 254 | 230 | 12.4 | 2.8 | 261 | 181 | 150 | 0.6 | 74 |
| B88 | E | CCC | ND | pMMR | None | MSS | 602 | 342 | 350 | 1.7 | 0.8 | 545 | 171 | 149 | 0.0 | 35 |
| B89 | O | Benign | ND | ND | ND | MSS | 538 | 308 | 328 | 0.6 | 0.0 | 388 | 134 | 230 | 0.0 |  |
| B90 | E | EAC | IA | pMMR | None | MSS | 588 | 265 | 223 | 3.6 | 1.2 | 512 | 150 | 124 | 0.0 | 38 |
| B91 | E | SC | IIIC2 | pMMR | None | MSS | 542 | 156 | 96 | 5.2 | 1.1 | 338 | 85 | 40 | 0.0 | 49 |
| B92 | E | AS | IB | ND | ND | MSS | 605 | 275 | 204 | 0.2 | 0.0 | 601 | 171 | 160 | 0.0 |  |
|  |  |  |  |  |  |  | C repeats |  |  |  |  | AC repeats |  |  |  |  |
| Biopsy | Tissue | Pathology | FIGO | IHC | Enzyme loss | Group | Loci | Biopsy | Blood | C loci shifted (%) R | C loci shifted (%) R<sub>2</sub> | Loci | Biopsy | Blood | AC loci shifted (%) R | Tumor fraction (%) |
| B93 | E | EAC | IA | dMMR | MLH1, PMS2 | MSI-H | 610 | 867 | 774 | 90.5 | 67.4 | 610 | 640 | 612 | 58.2 | 83 |
| B94 | E | SC | IB | pMMR | None | MSS | 604 | 303 | 390 | 16.1 | 2.5 | 503 | 99 | 338 | 0.3 | 67 |
| B95 | E | EAC | IA | pMMR | None | MSS | 617 | 274 | 306 | 2.1 | 0.2 | 580 | 170 | 232 | 0.3 | 48 |
| B96 | E | DDEC | ND | dMMR | MSH2 | MSI-H | 608 | 354 | 343 | 88.0 | 63.4 | 614 | 321 | 333 | 57.9 | 96 |
| B97 | E | EAC | ND | pMMR | None | MSS | 610 | 185 | 216 | 9.4 | 1.6 | 554 | 135 | 127 | 1.6 | 54 |

**Table S3:** Median detection and classification limits across measurement sizes. For each measurement size, medians within the 19 MSI-H and 68 MSS biopsies, in percent tumor fraction, to two significant figures. Detection requires either the count test or the sum test to pass. Each detection limit is the lowest tumor fraction at which 90% of simulated samples pass the indicated detection rule. Classification requires 90% of all simulated samples jointly to pass the sum test and receive a classification matching the biopsy’s group: *z*_*Q*_ *>* 3.09 for MSI-H or *z*_*Q*_ *< −*3.09 for MSS. Unreached biopsy limits were retained as infinite when computing medians.

|  |  | MSI-H |  | MSS |  |
| loci | molecules per locus | detection | classification | detection | classification |
|---|---|---|---|---|---|
| 100 | 50 | 3.3 | 12 | — | — |
|  | 100 | 2.2 | 7.5 | 48 | — |
|  | 300 | 1.3 | 3.9 | 24 | — |
|  | 1000 | 0.68 | 2.0 | 11 | — |
| 200 | 50 | 2.2 | 6.9 | 44 | — |
|  | 100 | 1.5 | 4.6 | 29 | — |
|  | 300 | 0.87 | 2.5 | 14 | 52 |
|  | 1000 | 0.48 | 1.3 | 6.9 | 24 |
| 400 | 50 | 1.5 | 4.4 | 30 | — |
|  | 100 | 1.1 | 3.0 | 20 | 50 |
|  | 300 | 0.61 | 1.6 | 10 | 26 |
|  | 1000 | 0.33 | 0.85 | 5.0 | 14 |
| 600 | 50 | 1.2 | 3.4 | 24 | 54 |
|  | 100 | 0.87 | 2.3 | 16 | 33 |
|  | 300 | 0.50 | 1.3 | 8.3 | 19 |
|  | 1000 | 0.27 | 0.68 | 4.1 | 9.9 |
| 1000 | 50 | 0.96 | 2.5 | 18 | 34 |
|  | 100 | 0.67 | 1.7 | 13 | 23 |
|  | 300 | 0.39 | 0.96 | 6.6 | 13 |
|  | 1000 | 0.21 | 0.52 | 3.3 | 7.0 |
| 2000 | 50 | 0.67 | 1.7 | 13 | 21 |
|  | 100 | 0.47 | 1.2 | 8.8 | 15 |
|  | 300 | 0.27 | 0.67 | 4.8 | 8.5 |
|  | 1000 | 0.15 | 0.36 | 2.5 | 4.6 |

All values are percent tumor fraction.
— denotes a median limit not reached within the simulated range.

## Supplementary Results

### S1 WGS comparison and POLE variants

For 59 biopsies (14 MSI-H, 45 MSS) with matched whole-genome sequencing (WGS) of biopsy and blood, we scored microsatellite instability with MSIsensor2 (Methods, Section 4.13). MSIsensor2 reports the percentage of unstable sites across its own site set. We compared these scores with each biopsy’s C-shift proportion and AC-shift proportion from the paired test (Figure 2b; Supplementary Figure S8b). Both shift proportions correlated with MSIsensor2 scores (Pearson *r* = 0.88 for C, 0.95 for AC). MSIsensor2 scores separated the two groups without overlap (MSS 0.9–3.8%, MSI-H 6.1–58%).

Mutation burden separated most biopsies by group (Supplementary Figure S8a). The 13 MSI-H biopsies with burden estimates had 24–111 variants per megabase. Five MSS biopsies had 33–717 variants per megabase, including the two with the pathogenic *POLE* P286R variant described below; the other 40 MSS biopsies had at most 10.9 variants per megabase (median 4.2). In the dMMR biopsy classified as MSS by STORM, the mutation burden (4.4 variants per megabase) and the MSIsensor2 score (3.5%) both fell within the ranges observed in MSS biopsies.

#### POLE variants

Two MSS biopsies, both endometrial and pMMR by IHC, carried the pathogenic *POLE* exonuclease-domain variant P286R (Parkash et al., 2019; León-Castillo et al., 2020), one with an additional V134D variant and the other with L1235I. They had 231 and 717 variants per megabase, the latter the highest mutation burden in the cohort, and both were MSS by MSIsensor2 (1.8% and 3.0%). Their C-shift proportions were 15% and 41%. The second was the highest C-shift proportion among MSS biopsies (Results, Section 2.5).

**Figure S8:**
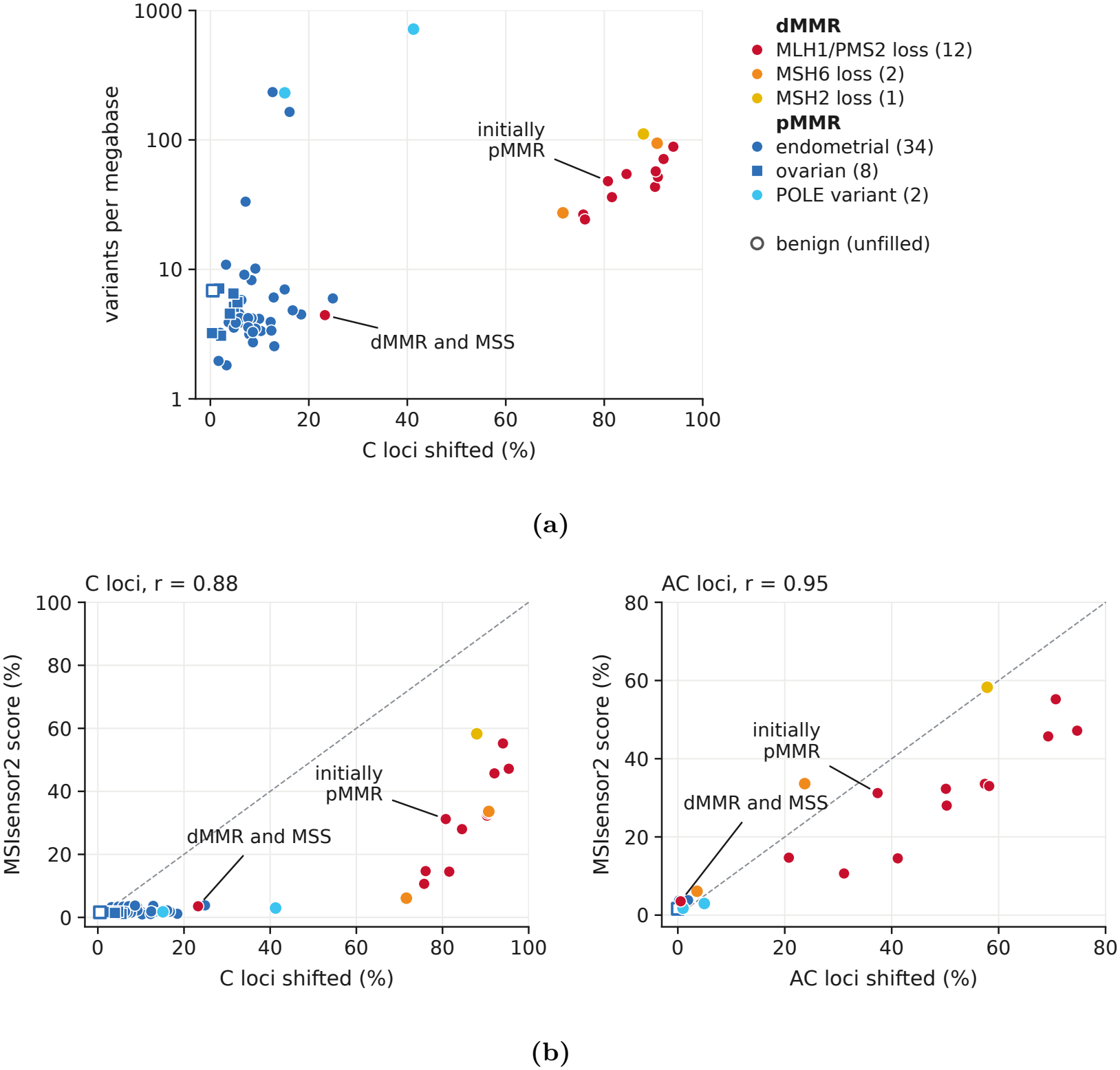
Whole-genome sequencing measures and shift proportions. **(a)** WGS variants per megabase against the C-shift proportion for the 58 biopsies with both measurements. **(b)** MSIsensor2 scores against C-shift proportions (left) and AC-shift proportions (right) for the 59 biopsies with matched WGS. The dashed line is *y* = *x*. Panel headings give Pearson’s *r*. Colors mark the IHC result after pathology re-review or a *POLE* variant, with undetermined IHC under pMMR; labels mark the biopsy initially called pMMR and the dMMR/MSS biopsy; circles mark endometrial and squares ovarian biopsies, unfilled where pathology was benign.

### S2 Biopsies without a tumor-fraction estimate

A biopsy received an estimate when it passed either detection test at native depth and at least one locus supported a per-locus estimate (Methods, Section 4.12). Ten of the 97 biopsies, all MSS, lacked one or both. Six had neither. Two had one supporting locus each but passed neither detection test. Two were detected but had no locus where the model and the paired test agreed on a shift. Table S4 lists the ten.

**Table S4:** Biopsies without a tumor-fraction estimate. Supporting loci are C loci with concordant paired-test and model shift calls and at least one modeled non-germline copy. Detection at native depth used all eligible C loci: the count test requires at least three loci passing their individual cutoff, and the sum test requires *z >* 3.09. All ten biopsies are MSS.

| Biopsy | Supporting loci | C loci passing the paired test | Summed excess *z* | Detected |
|---|---|---|---|---|
| B28 | 0 | 0 | −5.58 | no |
| B47 | 0 | 0 | −3.53 | no |
| B33 | 0 | 0 | 0.30 | no |
| B85 | 0 | 0 | 1.66 | no |
| B40 | 0 | 0 | 2.77 | no |
| B09 | 0 | 0 | 2.90 | no |
| B81 | 1 | 2 | 1.64 | no |
| B92 | 1 | 1 | 2.33 | no |
| B89 | 0 | 3 | 4.86 | count and sum |
| B41 | 0 | 0 | 5.42 | sum |

## References

1000 Genomes Project Consortium (2015). A global reference for human genetic variation. Nature 526, 68–74. doi:10.1038/nature15393.

Bao L, Pu M, Messer K (2014). AbsCN-seq: a statistical method to estimate tumor purity, ploidy and absolute copy numbers from next-generation sequencing data. Bioinformatics 30, 1056–1063. doi:10.1093/bioinformatics/btt759.

Bartley AN, Mills AM, Konnick E, et al. (2022). Mismatch Repair and Microsatellite Instability Testing for Immune Checkpoint Inhibitor Therapy: Guideline From the College of American Pathologists in Collaboration With the Association for Molecular Pathology and Fight Colorectal Cancer. Archives of Pathology & Laboratory Medicine 146, 1194–1210. doi:10.5858/arpa.2021-0632-CP.

Benjamin D, Sato T, Cibulskis K, Getz G, Stewart C, Lichtenstein L (2019). Calling Somatic SNVs and Indels with Mutect2. bioRxiv 861054. doi:10.1101/861054.

Bonneville R, Krook MA, Kautto EA, et al. (2017). Landscape of Microsatellite Instability Across 39 Cancer Types. JCO Precision Oncology 1, 1–15. doi:10.1200/PO.17.00073.

Carter SL, Cibulskis K, Helman E, et al. (2012). Absolute quantification of somatic DNA alterations in human cancer. Nature Biotechnology 30, 413–421. doi:10.1038/nbt.2203.

Chen S, Francioli LC, Goodrich JK, et al. (2024). A genomic mutational constraint map using variation in 76,156 human genomes. Nature 625, 92–100. doi:10.1038/s41586-023-06045-0.

Chung J, Maruvka YE, Sudhaman S, et al. (2021). DNA Polymerase and Mismatch Repair Exert Distinct Microsatellite Instability Signatures in Normal and Malignant Human Cells. Cancer Discovery 11, 1176–1191. doi:10.1158/2159-8290.CD-20-0790.

Clarke LA, Rebelo CS, Gonçalves J, Boavida MG, Jordan P (2001). PCR amplification introduces errors into mononucleotide and dinucleotide repeat sequences. Molecular Pathology 54, 351–353. doi:10.1136/mp.54.5.351.

Concin N, Matias-Guiu X, Vergote I, et al. (2021). ESGO/ESTRO/ESP guidelines for the management of patients with endometrial carcinoma. International Journal of Gynecological Cancer 31, 12–39. doi:10.1136/ijgc-2020-002230.

Coolbaugh-Murphy MI, Xu J, Ramagli LS, Brown BW, Siciliano MJ (2005). Microsatellite instability (MSI) increases with age in normal somatic cells. Mechanisms of Ageing and Development 126, 1051–1059. doi:10.1016/j.mad.2005.06.005.

Danecek P, Bonfield JK, Liddle J, et al. (2021). Twelve years of SAMtools and BCFtools. GigaScience 10, giab008. doi:10.1093/gigascience/giab008.

Dedeurwaerdere F, Claes KB, Van Dorpe J, et al. (2021). Comparison of microsatellite instability detection by immunohistochemistry and molecular techniques in colorectal and endometrial cancer. Scientific Reports 11, 12880. doi:10.1038/s41598-021-91974-x.

Diehl F, Schmidt K, Choti MA, et al. (2008). Circulating mutant DNA to assess tumor dynamics. Nature Medicine 14, 985–990. doi:10.1038/nm.1789.

Ferguson SE, Aronson M, Pollett A, et al. (2014). Performance characteristics of screening strategies for Lynch syndrome in unselected women with newly diagnosed endometrial cancer who have undergone universal germline mutation testing. Cancer 120, 3932–3939. doi:10.1002/cncr.28933.

Forbes SA, Beare D, Gunasekaran P, et al. (2015). COSMIC: exploring the world’s knowledge of somatic mutations in human cancer. Nucleic Acids Research 43, D805–D811. doi:10.1093/nar/gku1075.

Fu W, O’Connor TD, Jun G, et al. (2013). Analysis of 6,515 exomes reveals the recent origin of most human protein-coding variants. Nature 493, 216–220. doi:10.1038/nature11690.

Gallon R, McCormick L, Saetta A, et al. (2025). EMQN best practice guidelines for analysis and reporting of microsatellite instability in solid tumours. European Journal of Human Genetics 34, 134–146. doi:10.1038/s41431-025-01913-x.

Graham T, Halford S, Page K, Tomlinson I (2008). Most low-level microsatellite instability in colorectal cancers can be explained without an elevated slippage rate. The Journal of Pathology 215, 204–210. doi:10.1002/path.2351.

Guyot d’Asnières de Salins A, Tachon G, Cohen R, et al. (2021). Discordance between immunochemistry of mismatch repair proteins and molecular testing of microsatellite instability in colorectal cancer. ESMO Open 6, 100120. doi:10.1016/j.esmoop.2021.100120.

Halford S, Sasieni P, Rowan A, et al. (2002). Low-level microsatellite instability occurs in most colorectal cancers and is a nonrandomly distributed quantitative trait. Cancer Research 62, 53–57. PMID 11782358.

Hampel H, Frankel W, Panescu J, et al. (2006). Screening for Lynch Syndrome (Hereditary Nonpolyposis Colorectal Cancer) among Endometrial Cancer Patients. Cancer Research 66, 7810–7817. doi:10.1158/0008-5472.CAN-06-1114.

Jeanjean SI, Shen Y, Hardy LM, et al. (2025). A detailed analysis of second and third-generation sequencing approaches for accurate length determination of short tandem repeats and homopolymers. Nucleic Acids Research 53, gkaf131. doi:10.1093/nar/gkaf131.

Karczewski KJ, Francioli LC, Tiao G, et al. (2020). The mutational constraint spectrum quantified from variation in 141,456 humans. Nature 581, 434–443. doi:10.1038/s41586-020-2308-7.

Langmead B, Salzberg SL (2012). Fast gapped-read alignment with Bowtie 2. Nature Methods 9, 357–359. doi:10.1038/nmeth.1923.

Le DT, Uram JN, Wang H, et al. (2015). PD-1 Blockade in Tumors with Mismatch-Repair Deficiency. New England Journal of Medicine 372, 2509–2520. doi:10.1056/NEJMoa1500596.

León-Castillo A, Britton H, McConechy MK, et al. (2020). Interpretation of somatic POLE mutations in endometrial carcinoma. The Journal of Pathology 250, 323–335. doi:10.1002/path.5372.

Li H (2013). Aligning sequence reads, clone sequences and assembly contigs with BWA-MEM. arXiv 1303.3997. 1303.3997.

Lin DI, Quintanilha JCF, Danziger N, et al. (2024). Pan-tumor validation of a NGS fraction-based MSI analysis as a predictor of response to Pembrolizumab. npj Precision Oncology 8, 204. doi:10.1038/s41698-024-00679-7.

Liu X, Wu C, Li C, Boerwinkle E (2016). dbNSFP v3.0: A One-Stop Database of Functional Predictions and Annotations for Human Nonsynonymous and Splice-Site SNVs. Human Mutation 37, 235–241. doi:10.1002/humu.22932.

Loukovaara M, Pasanen A, Bützow R (2021). Mismatch repair protein and MLH1 methylation status as predictors of response to adjuvant therapy in endometrial cancer. Cancer Medicine 10, 1034–1042. doi:10.1002/cam4.3691.

McKenna A, Hanna M, Banks E, et al. (2010). The Genome Analysis Toolkit: A MapReduce framework for analyzing next-generation DNA sequencing data. Genome Research 20, 1297–1303. doi:10.1101/gr.107524.110.

MSIsensor2. Software repository. https://github.com/niu-lab/msisensor2.

Nádorvári ML, Kenessey I, Kiss A, et al. (2024). Comparison of standard mismatch repair deficiency and microsatellite instability tests in a large cancer series. Journal of Translational Medicine 22, 150. doi:10.1186/s12967-024-04960-y.

Nero C, Salvatore L, Duranti S, et al. (2026). Concordance Analysis of Microsatellite Instability via NGS and Mismatch Repair Deficiency via IHC in Endometrial and Colorectal Cancer. Targeted Oncology 21, 285–297. doi:10.1007/s11523-026-01197-1.

Parkash V, Kulkarni Y, ter Beek J, Shcherbakova PV, Kamerlin SCL, Johansson E (2019). Structural consequence of the most frequently recurring cancer-associated substitution in DNA polymerase ε. Nature Communications 10, 373. doi:10.1038/s41467-018-08114-9.

Parsons R, Li G-M, Longley MJ, et al. (1993). Hypermutability and mismatch repair deficiency in RER+ tumor cells. Cell 75, 1227–1236. doi:10.1016/0092-8674(93)90331-j.

Riedinger CJ, Esnakula A, Haight PJ, et al. (2024). Characterization of mismatch-repair/microsatellite instability-discordant endometrial cancers. Cancer 130, 385–399. doi:10.1002/cncr.35030.

Salipante SJ, Scroggins SM, Hampel HL, Turner EH, Pritchard CC (2014). Microsatellite Instability Detection by Next Generation Sequencing. Clinical Chemistry 60, 1192–1199. doi:10.1373/clinchem.2014.223677.

Schneider VA, Graves-Lindsay T, Howe K, et al. (2017). Evaluation of GRCh38 and de novo haploid genome assemblies demonstrates the enduring quality of the reference assembly. Genome Research 27, 849–864. doi:10.1101/gr.213611.116.

Sherry ST, Ward MH, Kholodov M, et al. (2001). dbSNP: the NCBI database of genetic variation. Nucleic Acids Research 29, 308–311. doi:10.1093/nar/29.1.308.

Shortt JA, Ruggiero RP, Cox C, Wacholder AC, Pollock DD (2020). Finding and extending ancient simple sequence repeat-derived regions in the human genome. Mobile DNA 11, 11. doi:10.1186/s13100-020-00206-y.

Strand M, Prolla TA, Liskay RM, Petes TD (1993). Destabilization of tracts of simple repetitive DNA in yeast by mutations affecting DNA mismatch repair. Nature 365, 274–276. doi:10.1038/365274a0.

Tao L, Raz O, Marx Z, et al. (2021). Retrospective cell lineage reconstruction in humans by using short tandem repeats. Cell Reports Methods 1, 100054. doi:10.1016/j.crmeth.2021.100054.

Vlasac IM, Stolrow HG, Thayer ZM, Christensen BC, Rivera L (2025). DNA-based cell typing in menstrual effluent identifies cell type variation by sample collection method: toward noninvasive biomarker development for women’s health. Epigenetics 20, 2453275. doi:10.1080/15592294.2025.2453275.

Wang K, Li M, Hakonarson H (2010). ANNOVAR: functional annotation of genetic variants from high-throughput sequencing data. Nucleic Acids Research 38, e164. doi:10.1093/nar/gkq603.

Wang Z, Moffitt AB, Andrews P, Wigler M, Levy D (2022). Accurate measurement of microsatellite length by disrupting its tandem repeat structure. Nucleic Acids Research 50, e116. doi:10.1093/nar/gkac723.

