## Supplementary Data 1 Molecule Counts for "Partial bisulfite conversion enables detection of microsatellite instability in cancers at single-repeat resolution": README.txt

STORM | Supplementary Data 1. Molecule counts

Each row represents one observed length in one library at one locus. Use biopsy, sample, locus_id and length_bp to identify a row. The two length-count files together contain 1,098,708 rows from 194 libraries. Lengths without observed molecules have no row.

n_molecules is the raw count. n_weighted and freq_weighted give the length-loss-corrected count and fraction. loss_factor is the correction weight. source_order preserves the order used to resolve ties. Use mono_norm for C and di_norm for AC.

See INDEX.csv for the contents, row counts and SHA-256 checksums. The CSV files use UTF-8 encoding and a header row.

The code B01 through B97 links each biopsy to its matched blood sample across the three supplements. The locus_id field starts at 0. The manuscript locus number is locus_id + 1. C repeats have IDs 0 through 629. AC repeats have IDs 630 through 1259. Lengths ending in _bp are in base pairs. Repeat lengths ending in _units are in repeat units.

MSI-H and MSS are the molecular groups. IHC refers to mismatch-repair protein staining. See the Methods for measurement and classification rules. Fractions are on a 0 to 1 scale. Columns ending in _pct or _percent use percentages. A blank indicates a missing or inapplicable value. A limit of inf indicates that the threshold was not reached.
