## Supplementary Data 2 Locus Analysis for "Partial bisulfite conversion enables detection of microsatellite instability in cancers at single-repeat resolution": README.txt

STORM | Supplementary Data 2. Locus analysis

Use biopsy and locus_id to join records. The allele table contains one row per germline allele in eligible biopsy–blood pairs. The A and B channels describe the two most abundant blood lengths. R measures the non-germline fraction. R1 and R2 separate changes by one unit from changes by more than one unit.

See INDEX.csv for the contents, row counts and SHA-256 checksums. The CSV files use UTF-8 encoding and a header row.

The code B01 through B97 links each biopsy to its matched blood sample across the three supplements. The locus_id field starts at 0. The manuscript locus number is locus_id + 1. C repeats have IDs 0 through 629. AC repeats have IDs 630 through 1259. Lengths ending in _bp are in base pairs. Repeat lengths ending in _units are in repeat units.

MSI-H and MSS are the molecular groups. IHC refers to mismatch-repair protein staining. See the Methods for measurement and classification rules. Fractions are on a 0 to 1 scale. Columns ending in _pct or _percent use percentages. A blank indicates a missing or inapplicable value. A limit of inf indicates that the threshold was not reached.
