## Supplementary Data 3 Figures and tables for "Partial bisulfite conversion enables detection of microsatellite instability in cancers at single-repeat resolution": README.txt

STORM | Supplementary Data 3. Figures, tables and analyses

Table S1 summarizes the cohort. Use the biopsy column in Table S2 to join individual results across files. Figure 3 and Figure S5 share tables. Use class C for Figure 3 and AC for Figure S5.

Detection by either the sum or count test is labeled OR. Table S3 gives percentages. The underlying detection limit tables give fractions. The group labels MSI-H and MSS correspond to msih and mss in column names. Table S4 lists the ten biopsies without tumor fraction estimates.

In detection_limits_grid.csv and Fig_4d_limits.csv, max_simulated_fraction is the highest fraction tested across both simulation grids. The dense grid records the native fraction rounded down to six decimal places. The reason field is blank when the OR detection limit was reached.

See INDEX.csv for the contents, row counts and SHA-256 checksums. The CSV files use UTF-8 encoding and a header row.

The code B01 through B97 links each biopsy to its matched blood sample across the three supplements. The locus_id field starts at 0. The manuscript locus number is locus_id + 1. C repeats have IDs 0 through 629. AC repeats have IDs 630 through 1259. Lengths ending in _bp are in base pairs. Repeat lengths ending in _units are in repeat units.

MSI-H and MSS are the molecular groups. IHC refers to mismatch-repair protein staining. See the Methods for measurement and classification rules. Fractions are on a 0 to 1 scale. Columns ending in _pct or _percent use percentages. A blank indicates a missing or inapplicable value. A limit of inf indicates that the threshold was not reached.
